# Stanford neuromodulation therapy decouples subgenual cortex from the default mode network: evidence from a randomized controlled trial in treatment-resistant depression

**DOI:** 10.64898/2026.12.18.26370924

**Authors:** Adam R. Pines, Huiwen Han, John P. Coetzee, Lena Kozyr, Nelson Descalço, Reece C. Jones, Andrew D. Geoly, Natalie Feng, Niharika Gajawelli, Lisa Borgmann, Irakli Kaloiani, Bora Kim, Ethan C. Makarewycz, Anna Chaiken, Noriah D. Johnson, Flint M. Espil, Gregory L. Sahlem, Anish Mitra, Ian H. Kratter, Jarrod Ehrie, David Spiegel, Manish Saggar, Camarin E. Rolle, Christopher W. Austelle

## Abstract

Stanford neuromodulation therapy (SNT) is a rapid-acting transcranial magnetic stimulation protocol for treatment-resistant depression. Although typically efficacious, how SNT-induced changes in brain activity unfold across individuals remains unclear. To precisely evaluate functional brain changes, we acquired a densely-sampled neuroimaging cohort of patients undergoing a double-blind randomized controlled trial for SNT (*N* = 20 active, 20 sham; 20 male, 20 female; mean age = 45.8, *s.d.* = 11.4; mean scans per patient after quality control = 10.6, *s.d.*= 2.7). Our *a priori* hypotheses were that SNT would decrease functional connectivity between the default mode network (DMN) and subgenual anterior cingulate cortex (sgACC; Hypothesis 1) and that attenuation of this connectivity would be associated with symptom improvement (Hypothesis 2). We report evidence that supports H1, and partially supports H2. Follow-up analyses revealed that DMN-sgACC connectivity attenuation temporally precedes symptom attenuation. As an exploratory analysis, we evaluated if a previously reported burst-breathing pattern characterized by alternating bursts of high and low-amplitude respiratory traces could account for variability in observed effects of SNT on connectivity. Burst-breathing interacted with the effect of SNT on functional connectivity, such that the effect of SNT was opposite across burst-breathing sessions. These results suggest that SNT may therapeutically decouple the DMN and sgACC at the group-level, but that variability in decoupling magnitude and respiration underlie variability in neuropsychiatric responses to SNT.

## Introduction

Major Depressive Disorder (MDD) is among the most common, costly, and disabling conditions across the world^1–3^. Despite the pervasiveness of MDD, effective treatment remains elusive for many patients. First-line treatments only modestly outperform placebo effects^4,5^, and patients with treatment-resistant depression (TRD) can spend years searching for treatments that adequately ameliorate their symptoms^6,7^. Because TRD can be life-threatening^8,9^, this gap can be lethal. Given the potentially fatal consequences of TRD, effective treatments that provide rapid symptom relief are critically needed.

Stanford Neuromodulation Therapy (SNT) is a rapid-acting transcranial magnetic stimulation (TMS) protocol characterized by 1) an accelerated 5-day treatment window, a notable consolidation of TMS sessions relative to conventional protocols^10,11^, 2) individualized targeting of a dorsolateral prefrontal cortical site maximally anticorrelated to subgenual anterior cingulate cortex (sgACC), a region associated with hyperactivity^12–14^ and hyperconnectivity^15–17^ in MDD, and 3) high-dose stimulation via intermittent theta-burst TMS pulses, mimicking an endogenous electrical rhythm associated with heightened plasticity^18–20^. SNT yields rapid symptom attenuation in MDD, with a 50-90% likelihood of remission following treatment^10,11,21,22^. However, the functional brain changes underlying successful and unsuccessful remission remain unclear.

Animal studies suggest theta-burst stimulation triggers multi-scale mechanisms of neuroplasticity, from disinhibiting long-term potentiation at synapses^20,23,24^ to attenuating responsivity of hemisphere-spanning networks of intratelencephalic neurons^25–27^. These studies suggest that SNT works in part through plasticity induction, but translation of such findings to human patients is non-trivial. Laboratory mice are homogeneous organisms, in stark contrast to the profound neuropsychiatric heterogeneity found in humans. Because humans may exhibit post-developmental plasticity specifically to support prominent inter-individual differences^28^, understanding how plasticity-inducing therapeutics like SNT yield functional brain changes across humans is essential to understanding and improving variable MDD remission rates.

Relatedly, human studies on the effects of SNT and TMS broadly have reported heterogeneous effects. The initial application of SNT reported decreased functional connectivity, or decoupling, of the sgACC and regions within the default mode network (DMN)^11^, and further investigation revealed attenuated sgACC activity^29^ and DMN coupling following SNT^30^. These reports are coherent with similar evidence of sgACC attenuation following non-SNT TMS^14,31^ and deep-brain stimulation^32,33^. However, subsequent studies have also reported null effects of SNT^30^ and non-SNT TMS^14,34,35^ on sgACC function, and intriguingly, that the relationship between TMS, sgACC signals, and symptom remission may depend on intermediate physiological states^36^. Fortunately, newer, more precise approaches to human neuroimaging may provide the means to resolve these conflicting reports. Effects that vary from patient-to-patient are more susceptible to being obscured by sampling variability^37–39^, but dense, within-patient sampling has emerged as an effective alternative to more precisely map complex interventions to changes in human brain function^39–42^. This approach may be particularly useful for investigating the sgACC, which is particularly susceptible to measurement error in functional magnetic resonance imaging (fMRI) compared to other brain regions^36,43–45^, and also for the DMN, which has spatial boundaries that vary dramatically from person-to-person^46–48^ that are typically unaccounted for in group-level analyses.

Accordingly, we conducted a double-blind randomized controlled trial of SNT for TRD with concurrent fMRI. We acquired two fMRI scans daily on each patient during treatment as well as immediately before and after treatment (after quality control *N* = 20 active, 20 sham; mean scans per patient = 10.6, *s.d.*= 2.7). The clinical results from this trial are reported elsewhere^21^. We used these data to test two pre-registered^49^ hypotheses: that SNT decreases functional connectivity between the default mode network and the sgACC, and that the magnitude of change would correspond to magnitude of depressive symptom attenuation. Follow-up analyses revealed temporal precedence in how neural and symptoms changes unfold in patients, and implicated a previously-reported “burst-breathing” respiratory pattern as an additional layer of variability in neuropsychiatric responses to SNT treatment.

## Results

### Patient Characteristics

Patients with TRD were randomized to sham or active SNT at equal ratios (**Table 1**) and scanned every day prior to their transcranial magnetic stimulation sessions (**Figure 1A**). Only the proportion of individuals identifying as Asian American were found to differ between active and sham arms (Chi-square = 4.33, *p* = 0.037). Each treatment day, patients completed the Immediate Mood Scalar^50^ (IMS) each morning immediately prior to scans and the Montgomery-Åsberg Depression Rating Scale^51^ (MADRS-SR) later in the afternoon (**Figure 1A**). Maudsley Staging Method Scores^52^ were also acquired at baseline visits. Clinicians also completed the clinician-rated MADRS^53^ each treatment day for each patient (MADRS-CR) immediately prior to MADRS-SR reporting. Further detail on patient inclusion are available in supplementary materials (**Figure S1**; **Subject Inclusion**), as well as in our original report^21^.

**Figure 1:**
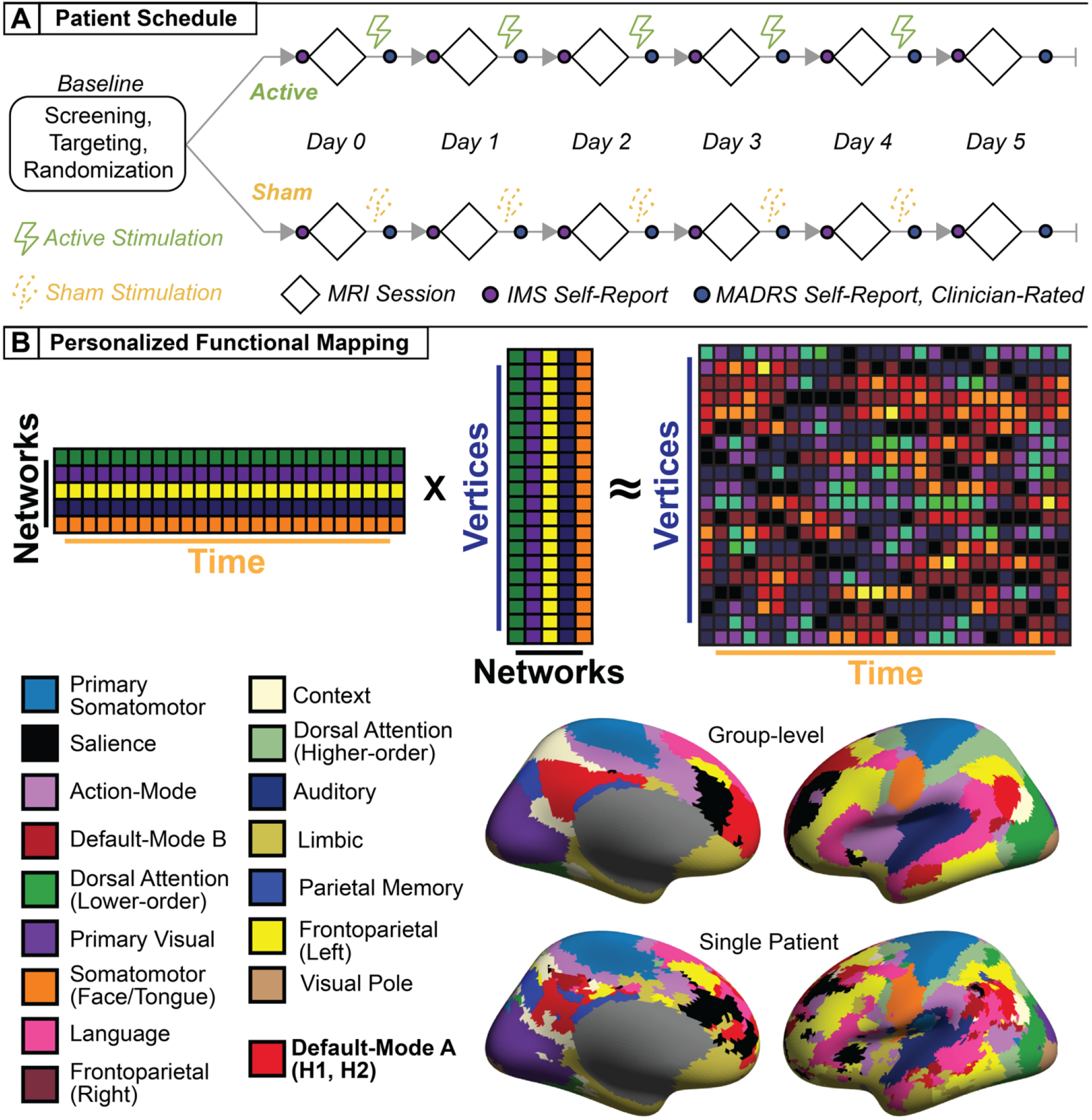
Trial and analytic workflow. **A)** Patients were screened and randomized to receive either active or sham SNT, targeted to the area of left dorsolateral prefrontal cortex with maximal anticorrelation to the subgenual anterior cingulate cortex in their pre-randomization targeting scans. Additional scans were conducted prior to every day of treatment and one day after treatment ended (Day 5) Symptom data were collected just prior to scans in the morning (IMS) and later in the afternoon (MADRS). **B)** Regularized non-negative matrix factorization (NMF) was used to derive tractable network components from full-cortex fMRI data. NMF minimizes reconstruction error of brain data while summarizing brain data as spatiotemporal components and satisfying additional coherence and contiguity regularization parameters (not depicted), here yielding 17 functional brain network components. As prior, NMF was first run at the group-level across all scans. This template solution was then used to initialize personalized brain network maps, which were then refit to single patients (**Figure S2**). The primary DMN (Default Mode A) was used to evaluate H1 and H2.

**Table 1.** Demographic and clinical characteristics of patients passing quality control for analyses. Reported race was not restricted to one category. IMS is reverse-scored relative to MADRS (higher score = lesser symptoms). Group differences were tested via Chi-square (categorical) or ANOVAs (continuous). Boldfaced p-value indicates statistical significance at α < 0.05.

|  | **Active SNT (N = 20)** | **Sham SNT (N = 20)** | ***p*-value** |
|---|---|---|---|
| **Gender**<br>Male<br>Female | 9<br>11 | 11<br>9 | 0.53 |
| **Age** (*s.d.*) | 44.3 years (*10.8*) | 47.4 years (*12.0*) | 0.39 |
| **Race**<br>White<br>Asian<br>American Indian/Alaska Native<br>Other | 18<br>1<br>0<br>2 | 14<br>6<br>1<br>0 | 0.11<br>**0.04**<br>0.31<br>0.15 |
| **Ethnicity**<br>Hispanic or Latino<br>Non-Hispanic or Latino | 1<br>19 | 3<br>17 | 0.29 |
| **Mean number of past episodes** (*s.d.*) | 3.0 (*2.7*) | 3.7 (*2.5*) | 0.39 |
| **Mean duration of current episode** (*s.d.*) | 69.2 months (*66.4*) | 46.2 months (*56.3*) | 0.25 |
| **Mean past antidepressant failures** (*s.d.*) | 4.6 (*1.7*) | 4.5 (*2.0*) | 0.80 |
| **Baseline IMS Score** | 34.4 (*9.2*) | 39.5 (*11.2*) | 0.13 |
| **Baseline MADRS-SR Score** | 15.6 (*3.4*) | 14.6 (*2.6*) | 0.31 |
| **Baseline MADRS-CR Score** | 28.1 (*5.9*) | 25.8 (*3.8*) | 0.15 |
| **Baseline Maudsley Staging Method Score** | 8.5 (*1.5*) | 8.4 (*1.5*) | 0.83 |

Our primary imaging outcome was change in resting state functional connectivity (FC) of the DMN and the subgenual anterior cingulate cortex (sgACC)^49^. Our *a priori* hypothesis was that reduction in FC between the DMN and the sgACC would be significantly greater in patients receiving active as compared to sham SNT (Hypothesis 1; H1). We also registered two secondary outcomes: the relationship between change in DMN-sgACC FC and self-reported MADRS scores in active vs. sham patients, and the relationship in change between DMN-sgACC FC and IMS scores in active vs. sham patients. We hypothesized that there would be a greater association between change in depression symptoms and change in DMN-sgACC FC in patients receiving active as compared to sham SNT (Hypothesis 2; H2). To evaluate these hypotheses, we leveraged our within-patient fMRI data volume to delineate the spatial boundaries of the DMN on a per-patient basis (DMN-A; **Figure 1B; Figure S2**). Because the sgACC is a region rather than a multi-region brain network, the sgACC was evaluated as an anatomically fixed region-of-interest. Further detail on scan-level inclusion is available in our supplementary materials (425 scans before session-averaging; mean scans retained per patient = 10.6, *s.d.* = 2.7; 219 sessions after session-averaging; **Quality control and image-level exclusions**). Our primary measure of scan quality, mean framewise displacement, was not associated with treatment arm, days of enrollment, or treatment response (**Figure S3**). All analyses not pre-specified in our clinicaltrials.gov protocol^49^ are referred to as follow-up analyses.

### SNT decouples the sgACC from the DMN

To test H1, we prespecified mixed effects models with autoregressive covariance structure, modeling DMN-sgACC FC as an outcome variable in a fixed effect interaction between time and treatment arm (active vs. sham)^49^. We found that DMN-sgACC FC decreased over treatment for the active SNT arm, but not the sham arm, resulting in a significant difference between arms (Cohen’s *d* = −0.677, *t*(177) = −2.09, *p* = 0.038; **Figure 2A**; **Table S1**). This relationship held across sensitivity analyses covarying for baseline differences in active vs. sham groups, scan quality, sex assigned at birth, and self-identified gender (*ps* ≤ 0.038; **Tables S2-S6**). Across models, autoregressive terms captured negligible variance (ϕ = 3.13 x 10^-9^), motivating us to evaluate simpler models for greater parsimony as follow-up analyses. Results were nearly identical in mixed effects models without autoregressive terms (Cohen’s *d* = −0.677, *t*(177) = −2.09, *p* = 0.038; **Table S7**), including after adjusting for covariates (Cohen’s *d* = −0.712, *t*(176) = −2.20; *p* = 0.029; **Table S8**; bivariate relations between covariates and DMN-sgACC FC depicted in **Figure S4**). These results support hypothesis 1, that SNT functionally decouples the DMN from the sgACC.

**Figure 2:**
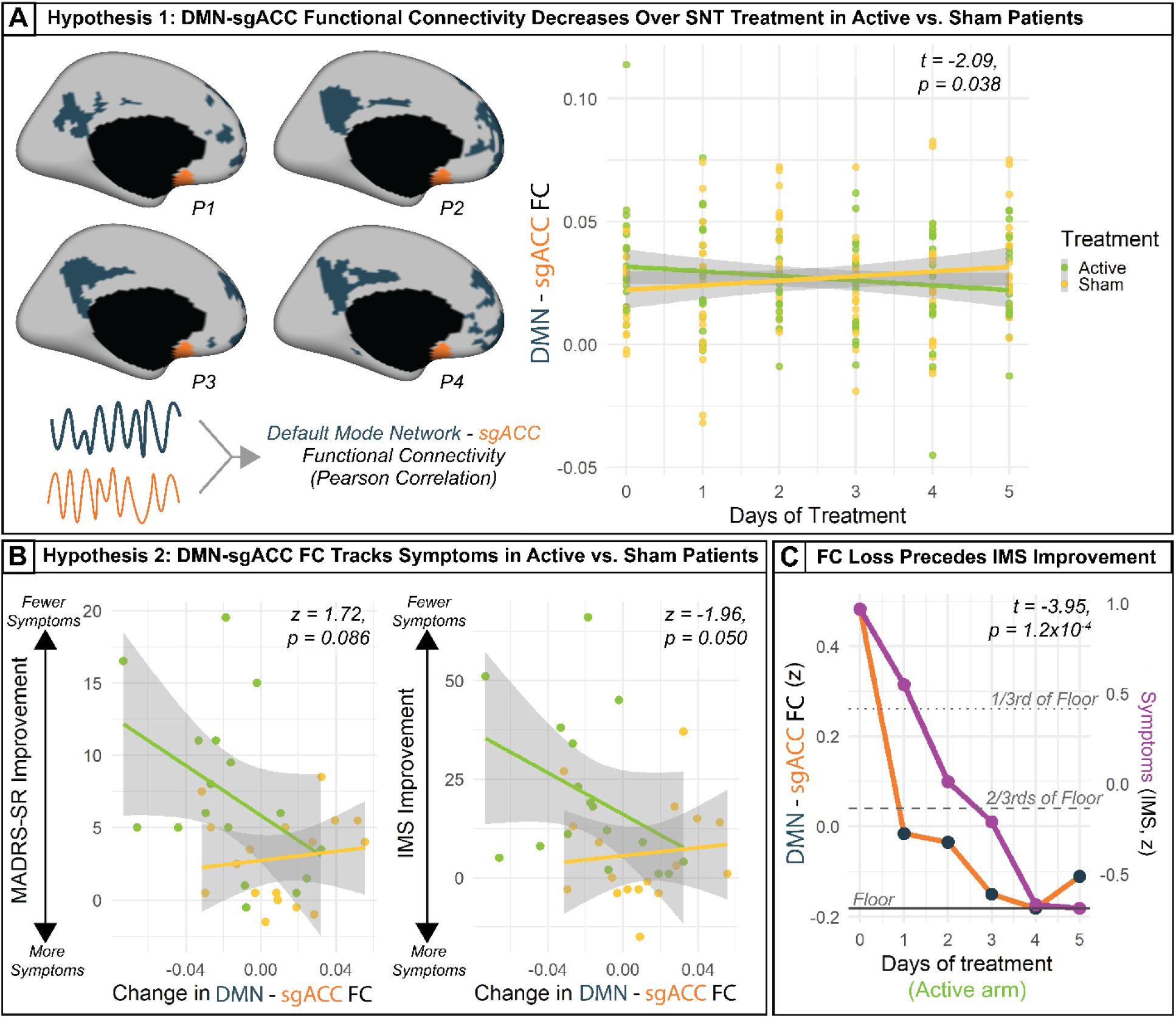
DMN-sgACC FC in relation to SNT and symptoms. **A)** Left: Regions-of-interest were personalized DMN boundaries and the sgACC: z-transformed correlations in fMRI signal between these regions were evaluated as functional connectivity (FC). Right: DMN-sgACC FC changes depended on treatment arm, exhibiting greater attenuation in the active condition (*t* = −2.09, *p* = 0.038). **B)** The relationship between DMN-sgACC FC attenuation and symptom improvement trended in the expected direction for MADRS self-report (*z* = 1.72, *p* = 0.086; left) but only met significance criteria for IMS (*z* = −1.96, *p* = 0.050; right). IMS is reverse-scored relative to MADRS, and IMS improvement is inverted for display only. Associations with self-report across days are presented in **Figure S6**. **C)** Cross-lagged panel analyses revealed that DMN-sgACC FC attenuation precedes symptom improvement on the IMS. Panel analyses leveraged using standardized within-patient data; mean within-patient *z*-scores over time are displayed for the active group, with IMS scores inverted for equivalence with FC. FC is depicted in orange, and IMS scores in purple. Equivalent plot for sham group in **Figure S7**.

### Daily sgACC-DMN decoupling tracks depressive symptom attenuation in active SNT

Next, we tested H2 by deriving the correlation between aggregate brain change (difference in DMN-sgACC FC between first and last visit) and aggregate symptom changes (difference in MADRS-SR, and IMS between first and last visit) for the active and sham groups, and comparing these correlations via a Fisher’s r-to-z transformation. For MADRS-SR, this relationship trended towards the expected difference between the active (*r*_active_ = 0.47) and sham group (*r*_sham_ = −0.17), but did not reach our two-tailed significance criteria (*z* = 1.72, *p* = 0.086; **Figure 2B**, left). Comparatively, changes in DMN-sgACC FC tracked improvement in IMS scores as expected, and met criteria (*r*_active_ = −0.48, *r*_sham_ = 0.21, *z* = −1.96, *p* = 0.050; **Figure 2B**, right). This effect was such that greater reduction in DMN-sgACC FC was associated with greater improvement in mood symptoms in active patients. As a follow-up analysis, we also evaluated MADRS-CR scores. This relationship was estimated in the same direction as MADRS-SR, but also did not reach significance (*r*_active_ = 0.38, *r*_sham_ = −0.05; *z* = 1.13, *p* = 0.258; **Figure S5**). Notably, follow-up analyses leveraging data from each day, rather than aggregate change scores per participant, revealed that IMS, MADRS-SR, and MADRS-CR tracked DMN-sgACC FC in the expected direction for the active, but not the sham group (|*ts*| ≥ 3.0, *ps* ≤ 0.003; **Figure S6, Table S9**). Effects were such that one standard deviation of DMN-sgACC FC decrease in active SNT corresponded to increase of 3.7 on IMS scoring, and decreases of 1.4 and 2.8 on the MADRS-SR and MADRS-CR, respectively. These results offer some support for hypothesis 2, that greater DMN-sgACC decoupling tracks greater therapeutic effects in TRD in active vs. sham SNT.

### sgACC-DMN decoupling precedes IMS score improvement

Next, we sought to evaluate if functional brain changes systematically preceded or proceeded symptom changes. As a follow-up analysis, we used cross-lagged panel models to see if current DMN-sgACC FC was associated with symptom measures from the next day, above-and-beyond symptom measures from the current day. DMN-sgACC FC was associated with future changes in IMS scores above-and-beyond current IMS scores (*t* = −3.95, *p* = 1.2×10^-4^; **Figure 2C; Figure S7**), but not for self-reported MADRS (*t* = −1.29 *p* = 0.199) or clinician-rated MADRS (*t* = −1.30, *p* = 0.195), or in the opposite temporal direction (IMS changes associated with future changes in FC; *t* = −0.57, *p* = 0.57). These results suggest that functional decoupling between the sgACC and DMN precedes IMS-measured symptom improvements.

### Burst-breathing interacts with effects of SNT on DMN-sgACC decoupling

Our results from the previous sections demonstrate that SNT tends to attenuate DMN-sgACC FC at the group-level, and suggests that variability in this neural response may in part account for variability in the magnitude of symptom improvements. Although the effect of SNT on DMN-sgACC FC was estimated to be medium-to-large (|Cohen’s *d*| = 0.677-0.712), we yielded only modest statistical confidence in this effect (*p =* 0.038-0.029), despite densely-sampled neuroimaging acquisitions. We next conducted an exploratory follow-up analysis to evaluate if a certain physiological pattern could further account for variability in DMN-sgACC FC changes. Specifically, a recent report found that a specific respiratory pattern characterized by alternating bursts of high and low-amplitude inhalations and exhalations^54^ substantially contributes to heterogeneity in TMS-driven sgACC FC effects in MDD^36^. To evaluate if “burst-breathing” contributed to observed variability in neural responses to SNT, count we annotated scans with burst-breathing where respiratory traces were available.

As before^36,54^, we found that burst-breathing was present in a minority of respiratory traces (**Figure 3A, B, C**), but disproportionately in men relative to women (Chi-square = 4.29, *p* = 0.038; **Figure S8**). Critically, we found a triple interaction with burst-breathing, such that DMN-sgACC FC attenuated with active SNT treatment over time in non-burst-breathing scans, but *increased* over time in burst-breathing scans (*t*(167) = 2.40, *p* = 0.017; **Figure 3D**; **Table S10**). This interaction was such that breathing-naïve estimates of SNT-induced DMN-sgACC decoupling are underestimated in normal breathing and mischaracterized (opposite direction over treatment) in burst-breathing sessions. Relative to the original model not accounting for burst-breathing, effects of SNT on DMN-sgACC FC were slightly larger in the non-burst scans and much larger in the burst-breathing group, but in the opposite direction (**Figure 3E**). This effect was robust to inclusion of all covariates (*t*(166) = 2.32, *p* = 0.021; **Table S11**). These results suggest that burst-breathing can also in part account for observed variability in SNT-induced DMN-sgACC FC changes.

**Figure 3:**
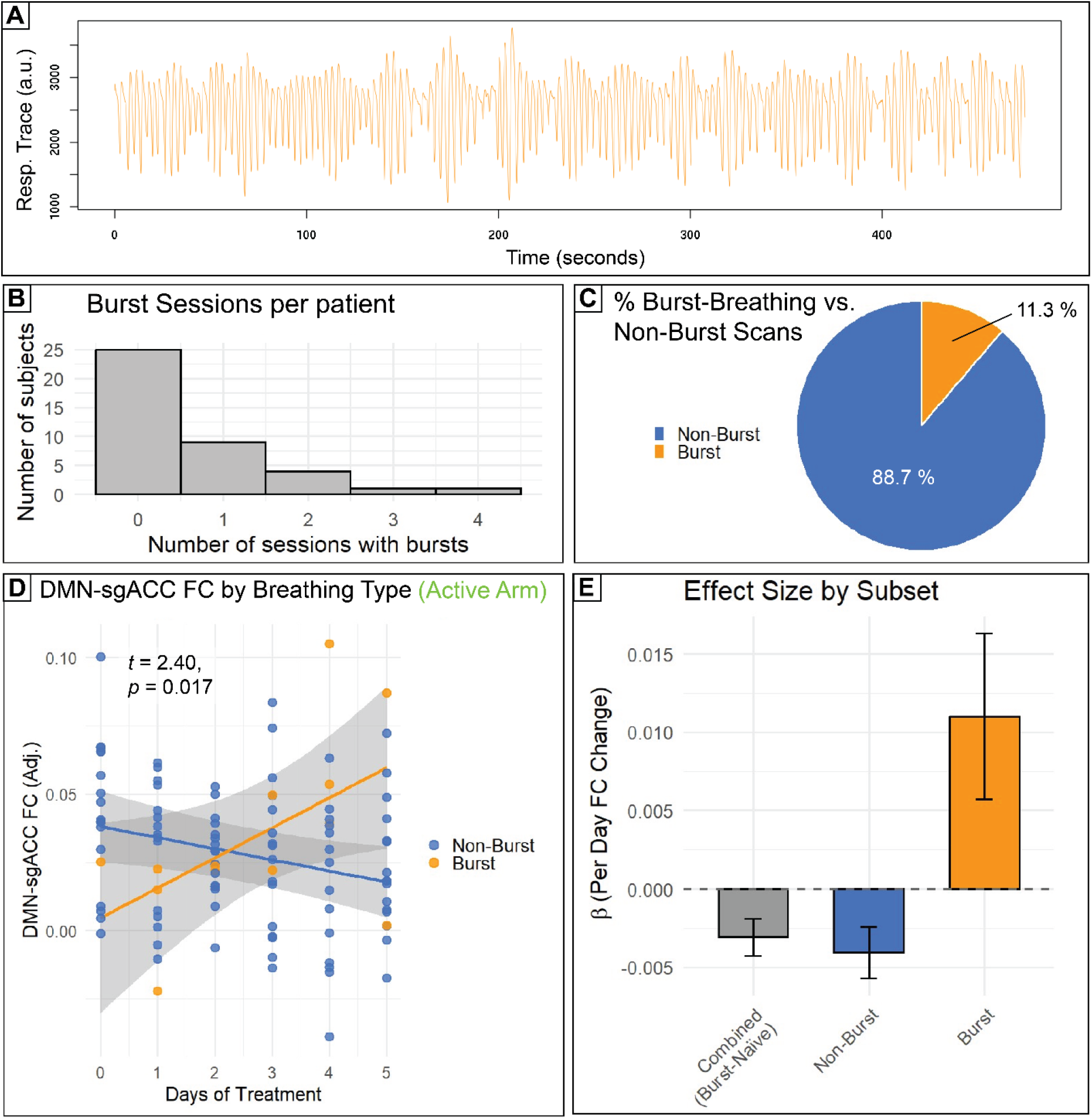
Burst-breathing is associated with distinct TMS-induced changes to DMN-sgACC FC. **A)** Example of burst breathing in the respiratory trace from a single scan. **B)** Burst breathing was rare within individual scan sessions, representing 11.3% of all scans (**C**). **D)** Analysis of burst-breathing revealed a triple interaction, such that non-burst breathers in the active arm exhibited greater DMN-sgACC FC attenuation than sham, but burst-breathers in the active group exhibited *increased* DMN-sgACC FC over time (*t* = 2.40, *p* = 0.017). **E**) Although burst breathing was found in a relatively small proportion of scans, burst breathing scans had an outsized impact on estimated changes in FC.

## Discussion

Using a large volume of within-patient data in a double-blind, randomized controlled trial, we found that SNT reduces FC between the sgACC and the DMN. FC changes tended to precede acute mood changes, and FC changes tended to be greater in patients that reported greater symptom improvements. Burst-breathing was implicated as an additional layer of heterogeneity in how the neuropsychiatric effects of SNT unfold across individuals. These findings suggest that SNT achieves its notable therapeutic effects in part via attenuating sgACC-DMN coupling, but that these effects unfold variably rather than uniformly from patient-to-patient.

At the group-level, these findings cohere with reports of stimulation-induced attenuation of sgACC-DMN functional connectivity^15,36,55,56^. The premise for our hypotheses (H1,H2) was that functional decoupling between these regions may represent therapeutic decoupling of the psychological functions typically associated with the sgACC and DMN. Specifically, the sgACC is associated with interoception and negative affect^12,57–60^, but evidence suggests that the sgACC can unduly bias interoception towards negative attributions in MDD^61–64^. At the same time, the DMN has been repeatedly associated with self-perception^56,65–71^, and overcoupling of the DMN with the sgACC may be one means by which self-perception becomes biased towards negative self-attributions in MDD^56,72,73^. Conversely, decoupling of the DMN from external regions has been associated with healthy neuropsychological function across the lifespan^74–81^, and decoupling of the DMN from limbic structures may be one means by which other brain stimulation therapies achieve efficacy^82,83^. Here, we demonstrated that SNT functionally segregates the DMN from the sgACC, and that greater segregation is associated with greater therapeutic effects. As such, decoupling neural processes serving self-perception from negative affective attributions may be one psychobiological means by which SNT achieves clinical efficacy^56,72^.

Notably, decoupling of the sgACC and DMN did not occur simultaneously with clinical improvements: decreases in sgACC-DMN FC systematically preceded decreases in IMS-measured MDD symptoms. The majority of sgACC-DMN FC attenuation occurred after just one day of treatment, although FC decreases continued for several days. This disproportionate early effect may be one reason why abbreviated TMS protocols^84^ and follow-up SNT treatments^85^ are efficacious. Even if symptom attenuation is delayed, therapeutic neural effects may manifest early on in treatment. Further, this temporally staggered process highlights one reason to monitor brain function in patients as they attempt new therapies^86–88^. If brain changes occur prior to mood changes across other treatments, evaluating treatment efficacy on the basis of neural changes could accelerate the lengthy trial-and-error process of matching MDD patients to a treatment likely to work for them.

Monitoring individual neural responses to SNT and TMS warrants deeper attention to individual neurophysiological heterogeneity. Breathing-linked variability in the functional response of sgACC to TMS may be a key consideration of evaluating patient variability^89^, and burst-breathing in particular has been associated with several neuropathologies^54^. Although respiration is often evaluated as a confound fMRI-indexed brain activity^90^, disregarding respiration-linked brain signals as artifactual may be premature. Respiratory patterns have been clearly and consistently linked to brain activity^36,91–97^, and neurophysiological measures independent of fMRI have been increasingly linked to TMS treatment responses^64,98,99^. Further, independent of the brain, breathing has been extensively linked to affective function^100–104^. Future work leveraging larger cohorts and multimodal neurophysiological recordings may elucidate how respiration factors into TMS responses and MDD specifically. Regardless of where burst-breathing falls on the spectrum of artifact to “true” neural events, our report of respiration-linked effects of SNT on sgACC FC changes suggests that burst-breathing is at least one source of variability in the effects of TMS on measured brain activity changes.

Our study was also subject to several limitations. First, our data volume was largely centered on within, rather than between-patient sampling. This approach afforded individual-level DMN delineation and characterization of longitudinal treatment trajectories, but large-cohort studies may be more effective for identifying patient heterogeneity with implications for treatment stratification^105–108^. Second, associations between DMN-sgACC FC and symptoms were inconclusive in our prespecified analyses, only reaching significance criteria for the IMS. Although future studies may also find differences in the sensitivity of various symptom measures to DMN-sgACC FC changes, here this discrepancy is likely at least in part attributable to several hours elapsing between scans and MADRS-S and MADRS-CR ratings, whereas the IMS was administered immediately prior to scans. Third, FC is a relatively coarse measure of brain function. Many therapeutic effects occur at finer spatial and temporal scales than observable with fMRI^21,26,27,29,33,109^, lying outside of the resolution of the fMRI methods employed in the current study. Fourth, while we specifically addressed patient-to-patient differences in the spatial boundaries of the DMN, the effects of SNT and TMS on the brain may be dependent on far more interpersonal differences than network localization^110^. Neuroplasticity continues to emerge as a common denominator in MDD therapeutics^24,111–119^, which calls the assumption that the effects of MDD therapeutics are entirely consistent from person-to-person into question. More specifically, humans may exhibit enhanced neotenous plasticity specifically to “de-tether” from shared evolutionary blueprints and uniquely adapt to individual-specific environmental demands^28^. That maturing human brains find increasingly unique ways to produce affective states^120^ is particularly relevant to MDD, as MDD typically does not begin until late in neurodevelopment^121^ and late-developing affective capacities like emotional regulation may not map onto common neural circuitry^122^. Relatedly, if MDD therapeutics act in part through plasticity induction, and plasticity promotes divergent rather than convergent neural adaptations across individuals, reliance on group-level statistical convergence risks misrepresenting “de-tethering” induced via interventions like SNT and TMS. As such, resolving neurotherapeutic plasticity responses that diverge across individuals may require some departure from classic group-level case-control comparisons.

These limitations notwithstanding, our analyses supported a pre-registered hypothesis regarding the effect of SNT on sgACC-DMN connectivity, delineated the time course of these effects relative to symptom improvement, and identified burst-breathing as at least one contributor to observed variability in brain-behavior associations. These findings serve both to ground the effects of SNT in at least one network-level mechanism and offer a path forward to delineating individual differences in responses to brain stimulation.

## Data Availability

All data presented in the present study are not publicly available as of Friday, December 18th 2026. All analysis code utilized for this manuscript is openly available at https://github.com/adpines/SNT_DMN-sgACC

## Acknowledgements

We would like to acknowledge the late Dr. Nolan R. Williams, who pioneered SNT and made this trial possible. Dr. Williams tirelessly served the participants and co-authors involved in this study, and his treatments continue to offer new hope to patients around the world.

Funding for this study was provided by the NIMH (R01MH122754), the Pritzker Neuropsychiatric Disorders Research Consortium, and by a Brain and Behavior Research Foundation Young Investigator Award to N.R. Williams. Additional support was provided by the generous philanthropic donors and foundations who supported the original trial, as acknowledged in Kratter et al. (World Psychiatry, 2026). A.P. was supported by the Walter V. and Idun Berry Foundation, and B.K. was supported by the Brain and Behavior Research foundation. G.L.S has collaborated with MagVenture and MECTA as part of investigator-initiated trials, consults for and has equity in the company Trial Catalyst LLC and has provided consultation to Indivior. We thank the study participants for their time and commitment, and we thank the members of the Stanford Brain Stimulation Lab who collected these data. This trial was registered at clinicaltrials.gov (NCT04739969).

## Methods

### Study design

Our double-blind, randomized, sham-controlled trial was prospectively registered in the US Clinical Trials registry (NCT04243798). Hypotheses 1 and 2 (**Figure 2A, B**) were included in this registration, whereas other analyses were considered follow-up analyses. The study was approved by the Stanford University Institutional Review Board, and all procedures were conducted in accordance with the standards outlined in the Declaration of Helsinki. All patients provided written consent before partaking in any study procedures. All treatment occurred between June 17^th^, 2021, and June 6^th^, 2024.

### Patient recruitment and randomization

All patients had a primary Major Depressive Disorder (MDD) diagnosis according to the DSM-5, were experiencing a moderate to severe depressive episode at baseline (clinician-rated MADRS ≥ 20), and had moderate-to-severe levels of treatment resistance (Maudsley Staging Method ≥ 7). Patients met further criteria for treatment resistance, as defined by past treatment failures using the Antidepressant Treatment History form^123^. Exclusion criteria were primary psychiatric diagnoses other than MDD, unstable symptoms between screening and baseline visits (defined as > 30% change in clinician-rated MADRS), intellectual disability, autism spectrum disorder, substance use disorder, active suicidal ideation (score ≥ 8 on Modified Scale for Suicidal Ideation^124^), contraindication to MRI, or any condition that would increase risks associated with intermittent theta-burst transcranial magnetic stimulation^125^. Patients with prior exposure to repetitive transcranial magnetic stimulation, non-response to electroconvulsive therapy, or depth-adjusted treatment dosage at >65% maximum stimulator output were also excluded. Patients were randomized to active or sham SNT in a 1:1 ratio without stratification in randomly selected block sizes of 2, 4, or 6 based on a random number generator. Further detail on psychiatric symptoms and electroencephalogram-measured changes can be found in a previous report^21^.

### Stanford Neuromodulation Therapy (SNT) intervention

The SNT paradigm was implemented as prior^10^. Briefly, baseline targeting scans were obtained prior to randomization for each patient. These scans included one structural MRI (T1-weighted, Flip angle = 12°, resolution = 0.9mm^3^) and 4 resting-state fMRI scans specifically for targeting sessions (Flip angle = 60°, Multiband acceleration factor = 6, resolution = 2.0 mm^3^, TR =1.3 s; 277 volumes per scan). The portion of left dorsolateral prefrontal cortex found to be maximally anticorrelated with the sgACC was used as an individualized target for both active and sham stimulation. Active stimulation was delivered with a MagVenture MagPro X100 transcranial magnetic stimulation device furnished with a Cool-B65 A/P coil, and individualized targets were localized with a Localite TMS navigator. Sham stimulation followed the same procedure, but the coil was flipped so the emitted electrical field projected outwards from the head.

After scanning, patients completed 10 SNT sessions per-day for 5 days. 1,800 pulses of intermittent theta-burst stimulation (3 50-Hz bursts at 5-Hz for 2-second trains, trains every 10 seconds) constituted each stimulation session. Inter-session intervals were 50 minutes^10^.

As adequate sleep is a safety requirement for SNT, study physicians had the option to prescribe a set of certain sleep medications prior to or during the course of SNT. In these instances, patients were instructed to take the medication the night prior to the stimulation session rather than during the day.

After the study, if patients initially met remission criteria (MADRS ≤ 10) after SNT but failed to meet remission criteria at follow up assessments beyond the window of the original study, they were offered additional SNT treatment. These treatments occurred in blocks of 2 days, up to a maximum of 6 additional treatments, up until a 1-month follow-up after initial treatment. Three patients in the active group and one in the sham group received additional SNT treatment.

All patients, clinical assessors, SNT operators, study physicians, and other study staff were blinded to treatment assignments. History of and active suicidal ideation was assessed with the Columbia-Suicide Severity Rating Scale^126^. Any potential emergent mania was monitored with the Young Mania Rating Scale^127^ at the end of each treatment day, as well as select follow-up visits. Adverse events were systematically screened for, and any positive responses were documented and reported to a study physician to determine if an adverse event had occurred. An independent data safety monitoring board reviewed study progress and safety at regular intervals.

### Measurement of psychiatric symptoms

The 12-item Immediate Mood Scaler^50^ (IMS) and Montgomery-Åsberg Depression Rating Scale^51^ (MADRS) were used to evaluate MDD symptoms daily. Both the self-reported and clinician-rated MADRS were administered. Sum scores were used for all analyses, and IMS sums were reverse-scored for visual equivalence with MADRS scores in presented in main-text figures.

### Daily magnetic resonance imaging

All scans were acquired at the Stanford Center for Cognitive and Neurobiological Imaging on a GE 3-Tesla Ultra-High Performance Magnetic Resonance system with a 48-channel head coil. T1-weighted structural images were acquired once per-session (Flip angle = 12°, resolution = 0.9mm^3^, TR = 6.4 ms), and resting-state functional images were acquired twice per-session (Flip angle = 60°, Multiband acceleration factor = 6, resolution = 2mm^3^, TR =1.3 s; 369 volumes per scan). Sessions also included anterior-posterior and posterior-anterior phase-encoding direction echo-planar images for subsequent susceptibility distortion corrections. Respiration and heart rate were monitored continuously throughout scans, but a data export issue rendered physiological traces obtained from the first resting-state scan incomplete. Scans occurred in the morning, roughly two hours prior to the first stimulation session of the day.

Images were first converted to the brain imaging data structure^128^ (BIDs). BIDs outputs were processed with fMRIprep^129^ (version 24.1.1). Through fMRIprep, structural images were corrected for intensity non-uniformity with N4 Bias Field Correction^130^. Brain surfaces were reconstructed with freesurfer^131^ (version 7.3.2) and resampled onto a 92,182 grayordinate brain template^132^.

Functional images also followed a standard preprocessing pipeline. Head-motion parameters were estimated with *mcflirt*^133^. B_0_ non-uniformity maps were estimated from corresponding anterior-posterior and posterior-anterior phase-encoded reference images, and resultant corrections were applied to functional images with *topup*^134^. Functional images were then co-registered to patient-specific structural images with boundary-based registration^135^. By combining functional-structural co-registration with co-registration between patient-specific structural images and a high-resolution template cortical surface^132^, functional images were brought into standardized space for subsequent processing.

We used the eXtensible Connectivity Pipeline^136,137^ (XCP-D, version 0.11.0rc1) for functional image post-processing. Specifically, the first four volumes of each acquisition were dropped to ameliorate the impact of non-steady-state volumes. We chose a conservative, 36-parameter head motion correction strategy (including global signal) to minimize the impact of data quality on observed results. Images were bandpass filtered between 0.01 and 0.08-Hz using a second-order Butterworth filter. The denoised and filtered images were then smoothed with a 4 mm full-width half-maximum kernel using Connectome Workbench^138^. All images were then downsampled to *fsaverage5* resolution (20,484 cortical vertices), also with Connectome Workbench, for subsequent analyses.

### Subject-level exclusions

Relative to the original clinical report^21^, we excluded an additional 7 patients from all analyses. Two patients did not pass functional image QC for any scans (Mean F.D. > 0.2 mm). One patient failed manual structural quality control, exhibiting poor cortical ribbon segmentation. Power outages prevented daily scans for another patient. Individualized target generation failed for one patient, resulting in non-equivalent target generation. Randomization was deviant for another patient, such that they were assigned to one treatment arm but received stimulation as if they belonged to the other. One patient was accidentally administered a different scanning protocol, in which daily functional scans were collected with differing acquisition parameters.

### Quality control and image-level exclusions

All scans underwent manual and automated quality control, and were excluded for failing either. Manual quality control for structural images was implemented by inspecting freesurfer-generated cortical ribbons: substantial deviation of estimates cortical surface boundaries (pial surface, grey-white interface, ventricular space) from observed boundaries resulted in exclusion. Manual quality control for functional images included inspection of cortical surface boundaries co-registered into functional neuroimage space, as well as carpet plots of each functional image time series. Quality control was performed at least twice for each image. 8 co-authors independently performed quality control (A.P., H.H., L.K., R.J., A.G., N.F., N.G., L.B.) after jointly performing quality control on a subset of patients to establish shared quality standards. Automated quality control for structural images was performed by excluding instances where euler-numbers exceeded 100^139^, although no subjects with such euler-numbers passed manual structural QC. Automated functional quality control was performed by excluding instances where mean framewise displacement exceeded 0.2mm^140^.

### Individualized DMN Network Boundaries

As prior, we used regularized non-negative matrix factorization (NMF) to obtain individualized network estimates for 17 networks^141–144^. NMF factorizes data into a lower-rank number of interpretable, non-negative, components^145^. For functional brain networks, this corresponds to decomposing brain data matrices (blood oxygen level-dependent signal in spatial locations over the timecourse of the scan) into a lower-rank number of network components with spatial maps and corresponding time courses. Regularized NMF is further adapted for functional brain data, employing group-consensus priors to ensure patient-to-patient correspondence of network components, and spatial regularization to minimize the influence of local noise^141^. To obtain discrete network parcels from continuous network components, a winner-take-all approach (max network loading at any one cortical vertex = that vertex’s primary network) was deployed as prior^142–144,146^. See Li et al., 2017 for further details of the method, as well as extant code repositories on practical implementation (https://github.com/hmlicas/Collaborative_Brain_Decomposition; https://github.com/PennLINC/multiscale).

NMF yielded two Default-Mode Networks: one medial-predominant (DMN-A) and one lateral-predominant (DMN-B) component (**Figure S2**). As the literature motivating this study overwhelmingly implicated medial aspects of the DMN^15,17,56,72,147–158^, we proceeded with DMN-A as the network of interest for all analyses.

### Operationalization of functional connectivity

After identifying Default Mode network maps for each patient, the timeseries of vertices lying within the DMN were correlated with vertices within the subgenual anterior cingulate (sgACC; Brodmann area 25^159^). The average per-scan measurement of Pearson correlations between all DMN and sgACC vertices constituted our measure of DMN-sgACC functional connectivity, which were Fisher z-transformed and averaged within treatment days for analyses. If only one scan passed quality control, this scan was used for the day-averaged value rather than averaged with the quality control-failing scan.

### Operationalization of burst breathing

The lead author completed the burst-breathing identification training provided by a previous publication on burst-breathing in functional magnetic resonance imaging^54^. Breathing traces were only available for the second of the two resting-state scans acquired every day. Accordingly, all burst-breathing analyses were conducted on this half of the neuroimaging data, which were equivalently z-transformed and analyzed as a per-day measurement.

### Statistics

For evaluating the effect of SNT on DMN-sgACC, we modeled DMN-sgACC as the dependent variable with days of treatment and treatment arms as independent variables. Given the large within-patient data volumes acquired, mixed effects models were implemented to evaluate covariates of interest and nuisance covariates while accounting for non-independence of within-subject observations with random intercepts. Specifically, DMN-sgACC FC was construed as a dependent variable in the following linear model (**Tables S1-S8**):

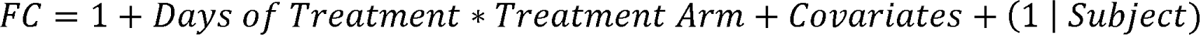

Our pre-specified model for H1 did not include additional covariates, but included an autoregressive term as a continuous time covariate to attempt to capture greater similarities in FC measurements between scanning days closer together in time. Given negligible variance captured by this autoregressive term, we reverted to mixed effects models without an autoregressive term for all subsequent follow-up analyses. We also pre-specified that baseline characteristics exhibiting group differences between active and sham would be included as covariates. Asian ethnic identity met this criterion. We also included sex assigned at birth, gender identity, and mean framewise displacement (our primary image quality control metric) as additional covariates in sensitivity analyses. Effect sizes were calculated relative to baseline standard deviation of FC values, pooled across arms.

For evaluating the associations between FC and symptoms in active versus sham groups, we first implemented Shapiro-Wilk normality to determine if brain and symptom changes were non-normally distributed to determine if Pearson or Spearman-rank correlations were appropriate for evaluating brain-symptom change correspondence. As prespecified for H2, Fisher r-to-z transforms were utilized to evaluate difference in correlations between aggregate brain-symptom change correlations between active and sham arms.

Follow-up analyses leveraged FC and symptom measurements from each day, rather than aggregate change scores across treatments. To account for non-independence of observations obtained from the same patients, we implemented mixed effects models with random intercepts for each subject such that:

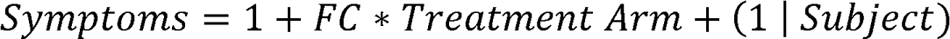

where symptoms were defined as either MADRS-SR sum scores, MADRS-CR sum scores, or IMS sum scores.

Cross-lagged panel analyses were implemented by 1) standardizing brain and symptom values within-patients (*z*-scoring) 2) evaluating if connectivity at visit (*t*) were associated with symptoms at the next visit (*t* + 1), above-and-beyond the symptom measurements at the prior timepoint (*t*) in mixed effects models (random intercept)^160^.

For respiratory analyses, burst-breathing classification was included as an additional covariate, with our effect of interest being the interaction between days of treatment, study arm, and breathing pattern (normal vs. burst-breathing). Outside of burst-breathing and burst-breathing interactions, these models were identical to those performed for our primary analyses (covarying for sex assigned at birth, gender, Asian identity, mean framewise displacement, days of treatment, and active vs. sham arm). These models took the form of

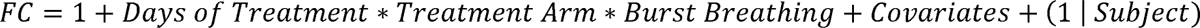

Subsequent effect sizes were calculated and compared from a model excluding burst-breathing (Breathing-Naïve) and a model including burst-breathing as an interaction term.

For all analyses, reported *p*-values are two-tailed.

## Code availability

All analysis code is available alongside a plain-English walkthrough at https://github.com/adpines/SNT_DMN-sgACC.

## Supplementary Materials

### Supplementary Figures

**Figure S1:**
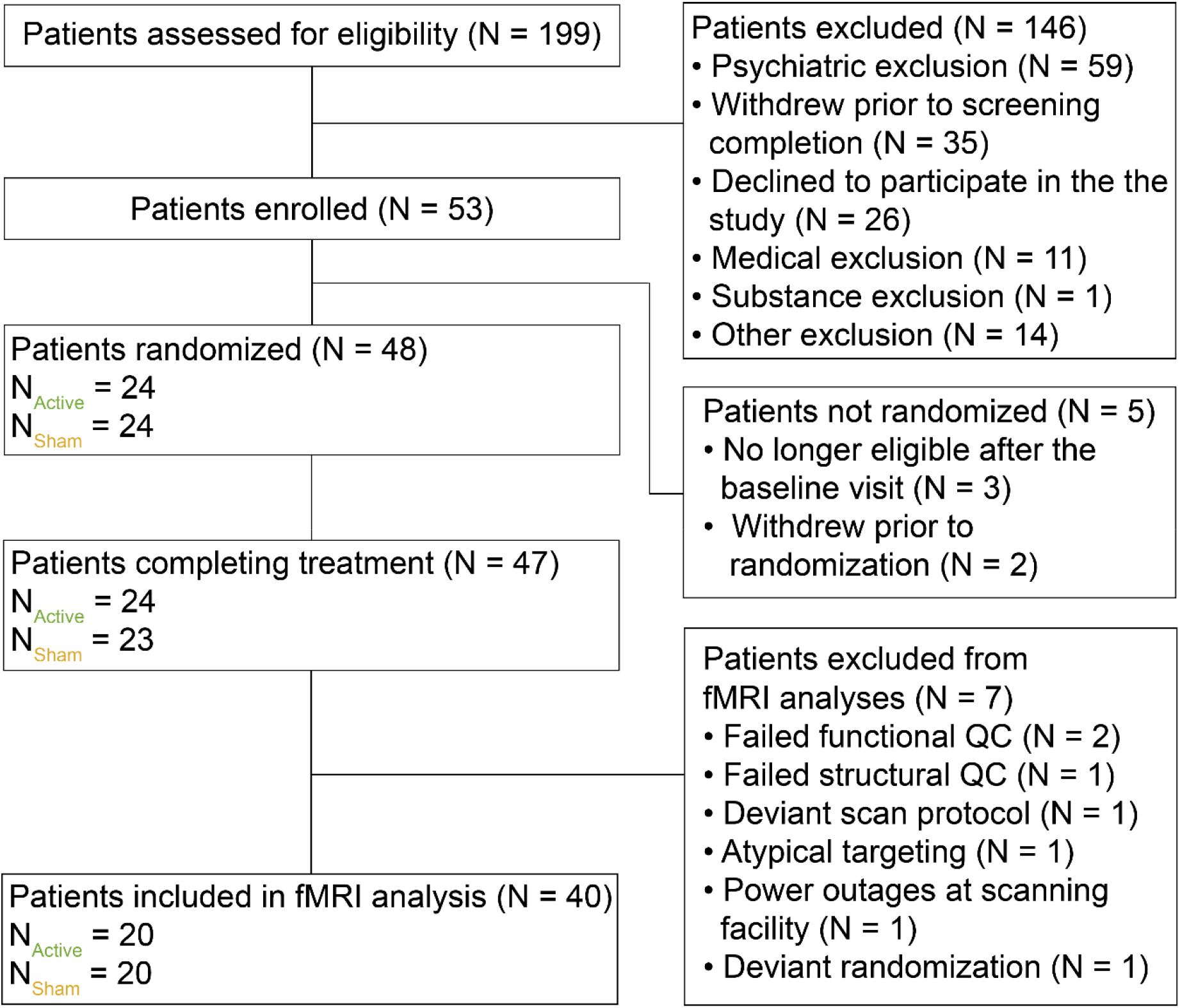
Consort chart detailing subject inclusion. Out of enrolled patients, dropout and attenuation of MDD symptoms beyond the threshold for inclusion criterion between enrollment and randomization incurred loss of 5 patients. Out of randomized patients, one patient did not complete treatment. Out of patients completing treatment, two patients failed functional MRI quality control, one patient failed structural MRI quality control, and isolated instances of atypical target generation, power outages at the scanning facility, and atypical randomization incurred loss of 7 additional patients.

**Figure S2:**
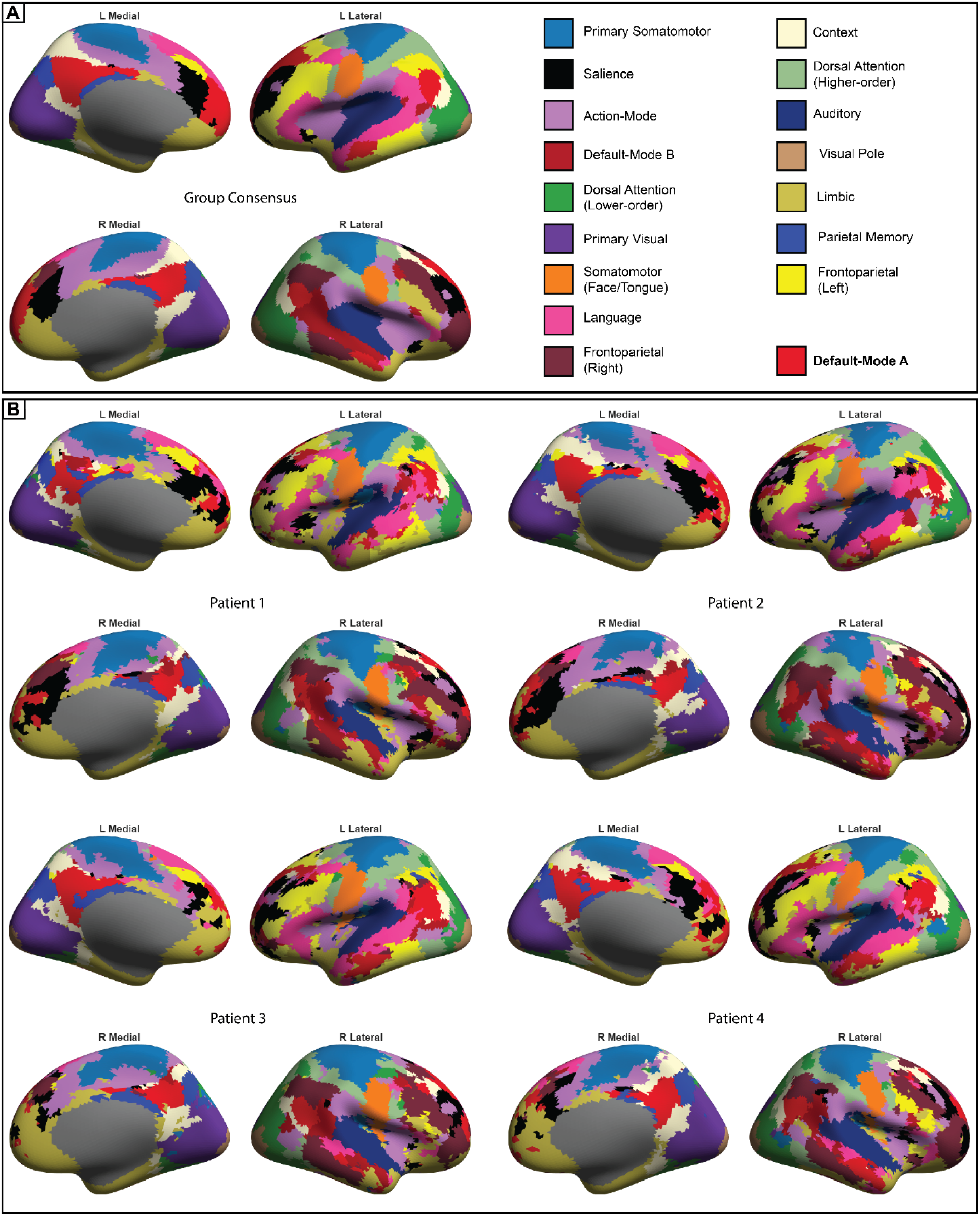
Group and individually-mapped functional networks. **A)** Group-level NMF revealed well-documented functional networks across the cortical surface, which were then personalized for each patient (**B**). Example patients are the same as those presented in Figures 1 and **2**.

**Figure S3:**
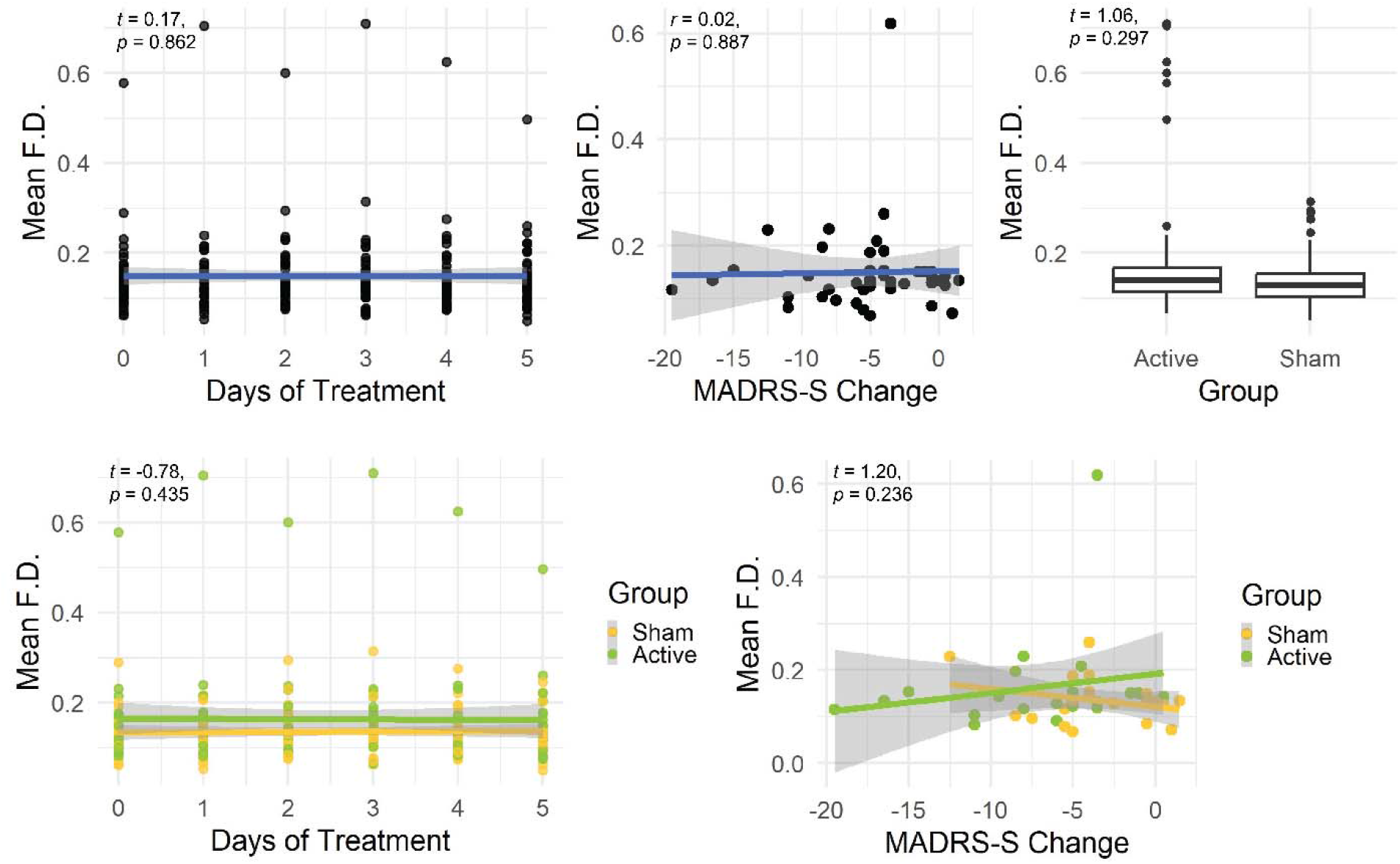
Data quality by treatment days, response rates, and treatment arms before quality control. No comparisons exhibited evidence for systematic data quality differences across days, treatment response, or between groups (top) or in group-by-days or group-by-response interactions (bottom). Note average mean F.D. (framewise displacement) across both scans from each day was tested for full equivalence with other analyses, but mean F.D. < 0.2 quality control was implemented at the level of scans.

**Figure S4:**
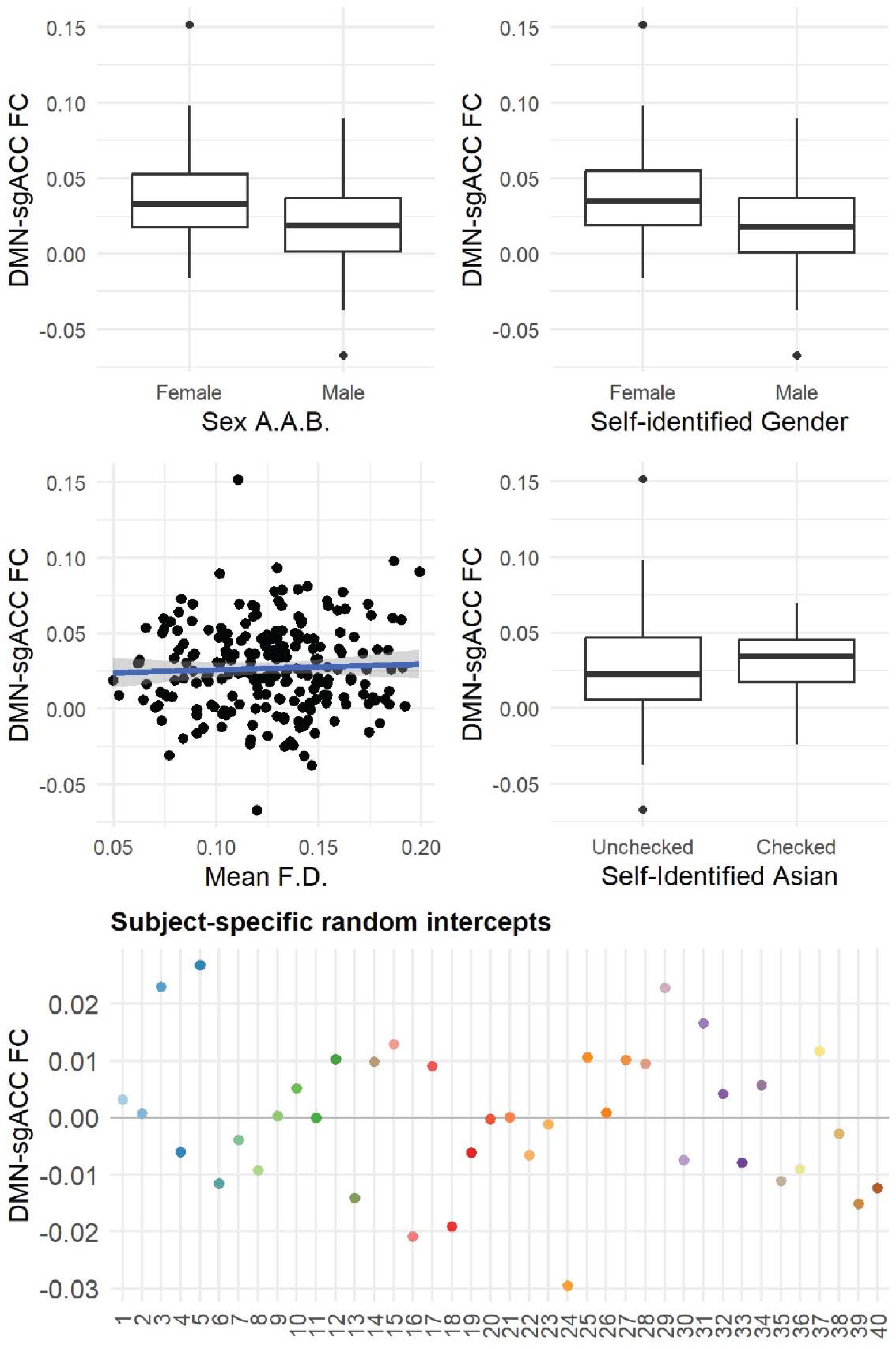
Bivariate relations between covariates and DMN-sgACC FC. Sex assigned at birth (A.A.B), Gender identity, Mean Framewise Displacement (F.D.) and Asian racial identity were included as fixed-effect covariates in evaluating the relation between treatment arm and DMN-sgACC FC over time. Subject-level random intercepts were included as random effects. Random intercepts derived from simplified, fully-adjusted model (**Table S8**).

**Figure S5:**
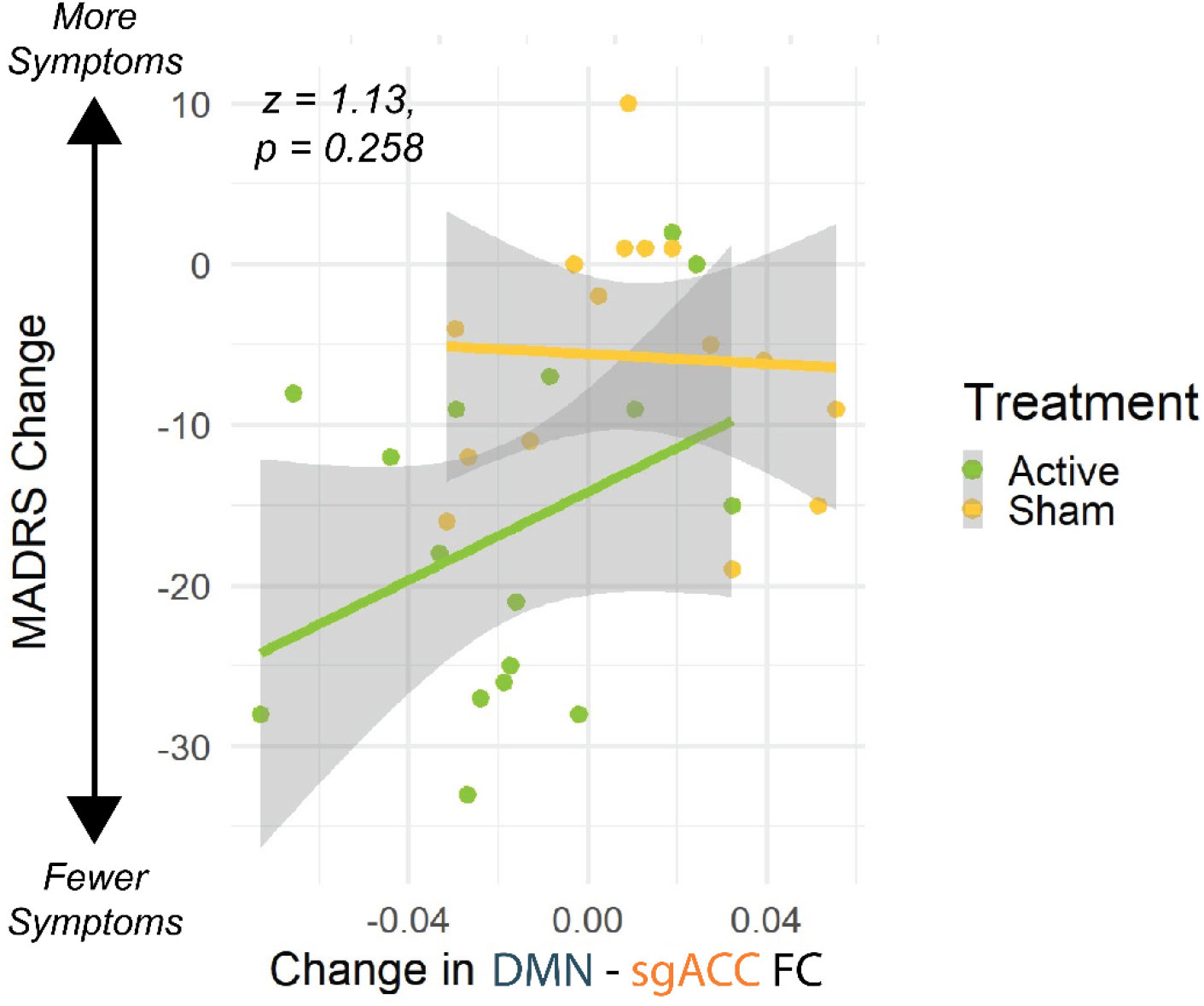
Net change in DMN-sgACC FC and clinician-rated MADRS. Degree of DMN-sgACC FC attenuation did not significantly track symptom improvement in active vs. sham patients, as measured via MADRS clinician-report (*z* = 1.13, *p* = 0.258).

**Figure S6:**
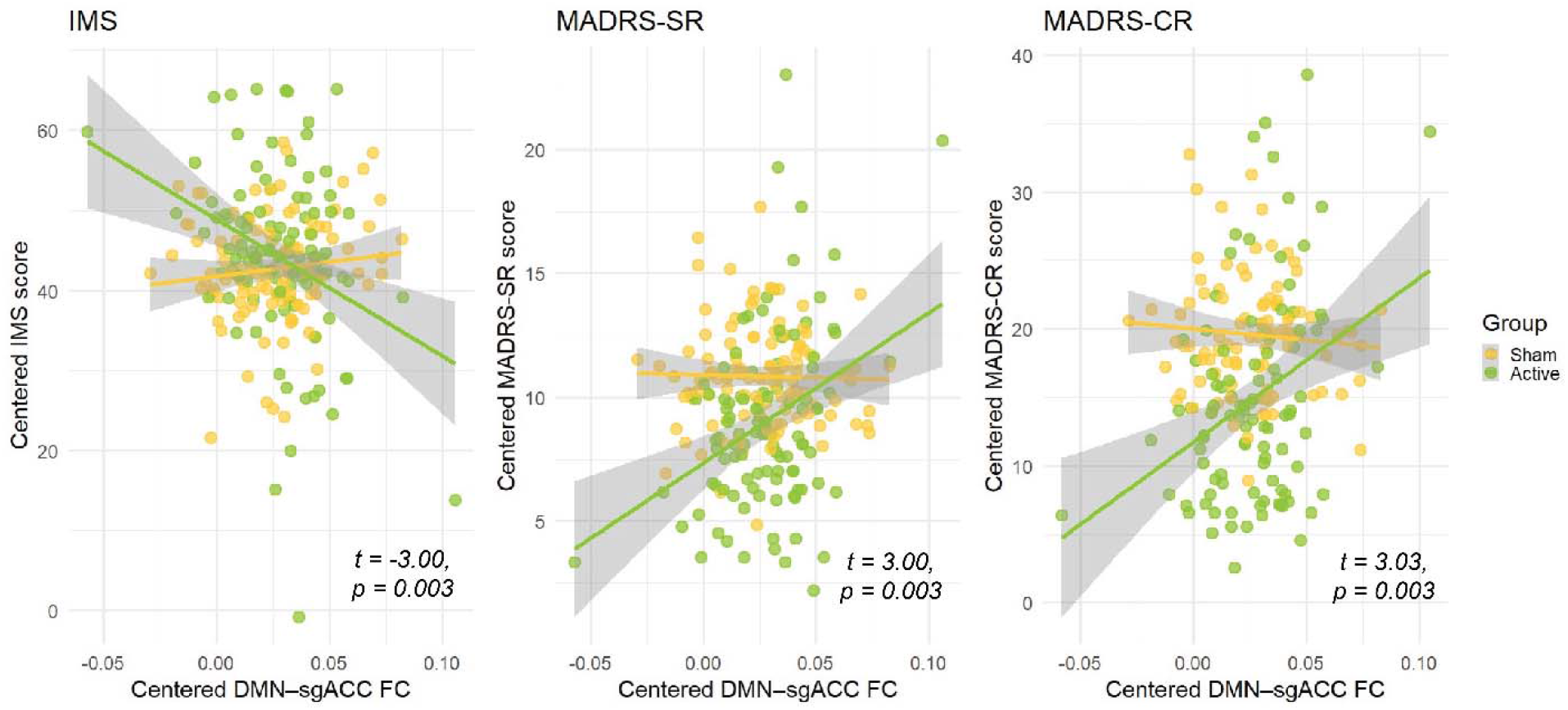
DMN-sgACC FC and symptom scores per day. Per-day measurement of symptom scores and DMN-sgACC were significantly associated for the IMS (*t*(177) = −3.00, *p* = 0.003), MADRS-SR (*t*(177) = 3.00; *p* = 0.003) and MADRS-CR (*t*(177) = 3.03; *p* = 0.003). Note IMS is reverse-scored relative to MADRS, such that lower scores reflect greater symptom burden. Patient mean values were centered on group mean values for plotting to reflect subject-level intercepts included in models (**Table S9**).

**Figure S7:**
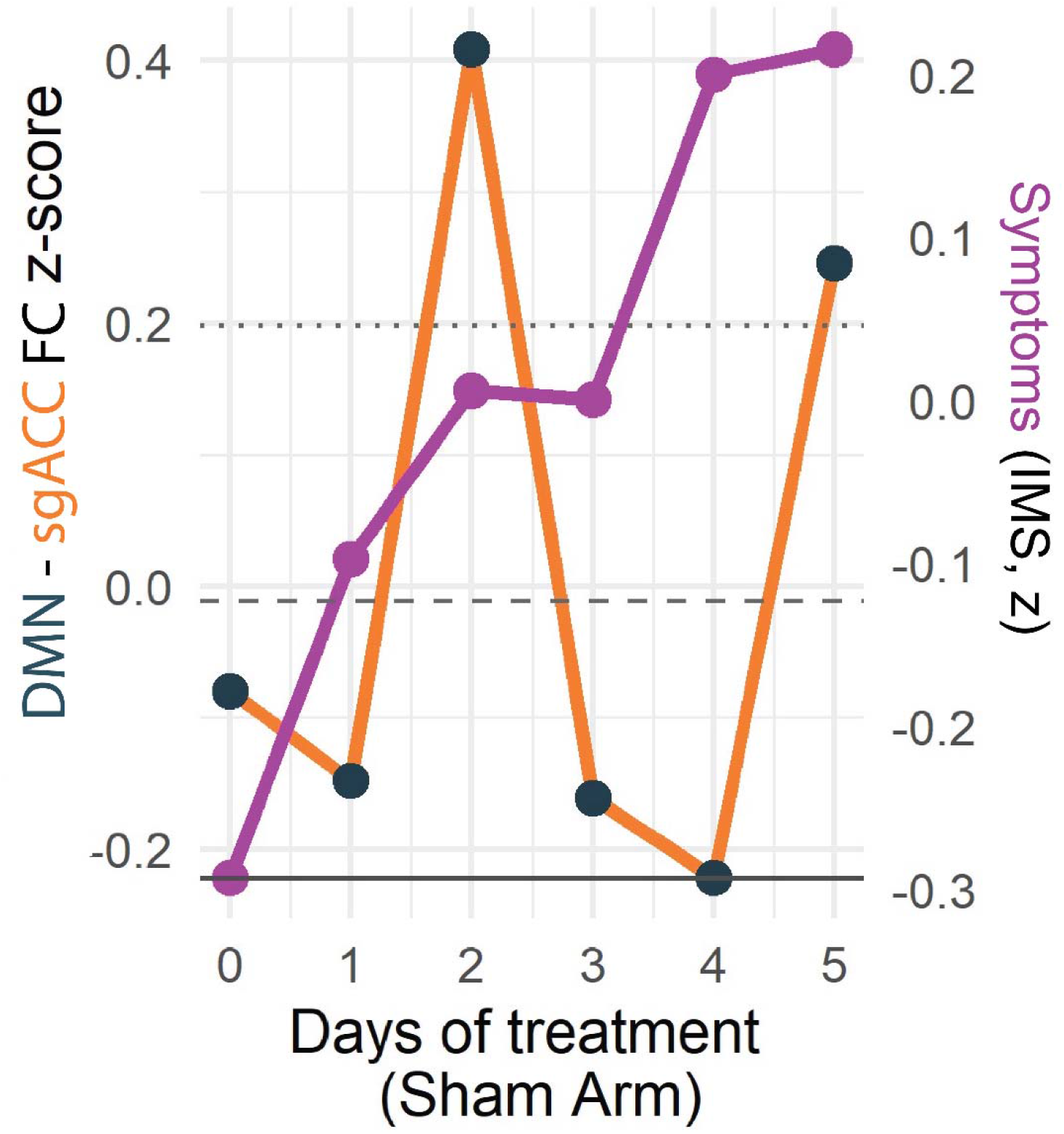
Temporal sequence of FC and IMS scores in sham arm. Mean within-patient *z*-scores over time in the sham arm. All scores were standardized to within-subject *z*-scores for cross-lagged panel analyses. Dotted line = 1/3^rd^ of floor values, dashed line = 2/3rds, solid line = minimum sham-average z-scores over treatment duration. FC is depicted in orange, and IMS scores in purple.

**Figure S8:**
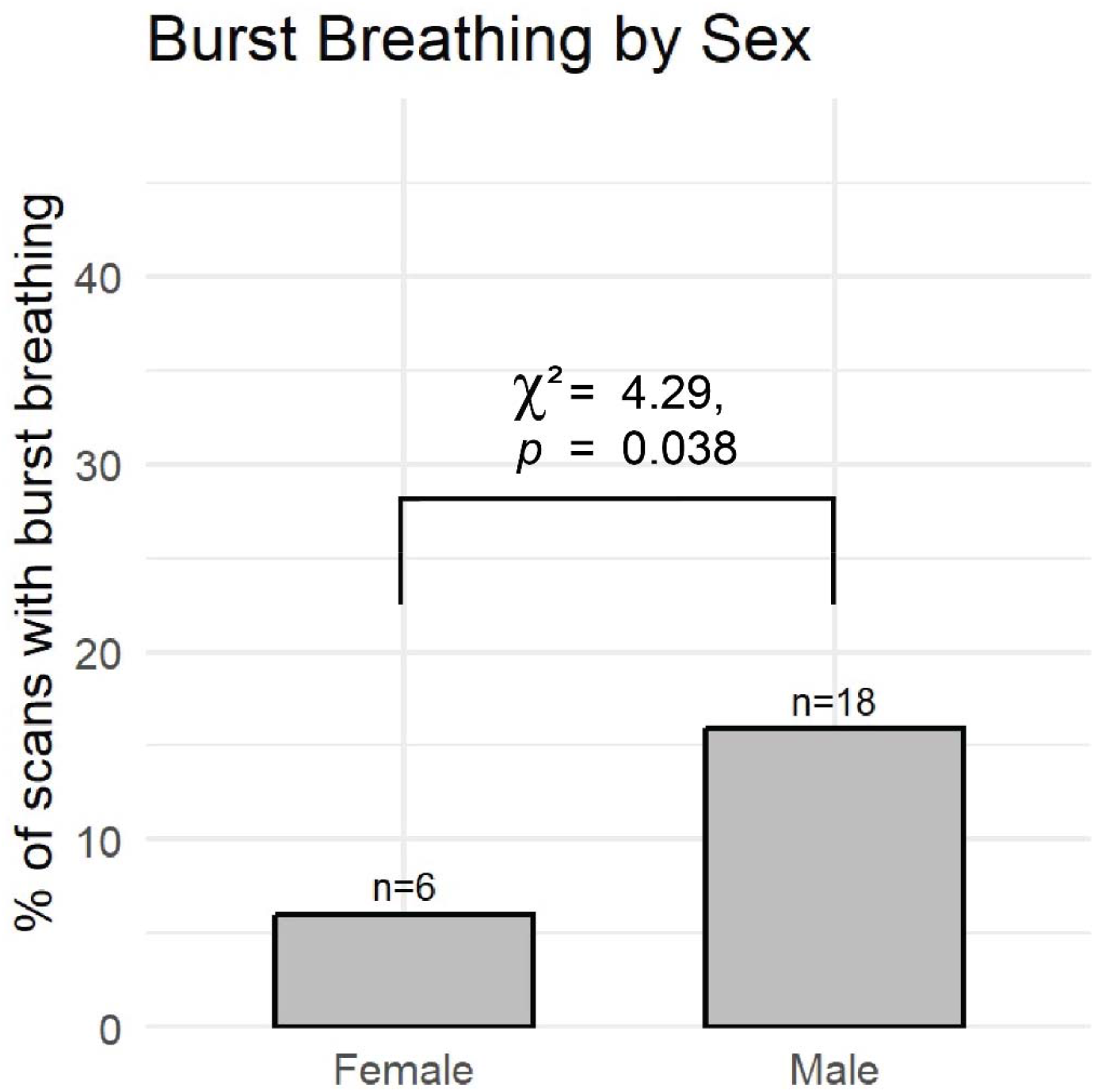
Sex differences in occurrences of burst breathing. In line with prior reports^53,54^, burst breathing occurred more often in men than women (Chi-square = 4.29, *p* = 0.038).

### Supplementary Tables

**Table S1:** Fixed effects in unadjusted autoregressive model. DMN-sgACC FC was specified as the outcome variable. Modeling included subject-level random intercepts and specification of an autoregressive covariance structure, such that scanning sessions occurring more closely in time were expected to be more similar.

| **Term** | **Beta** | ***t*-statistic** | ***Degrees of freedom*** | ***p*-Value** |
|---|---|---|---|---|
| **Days of Treatment** | 0.001 | 0.858 | 177 | 0.482 |
| **Arm (Active)** | 0.010 | 1.254 | 38 | 0.217 |
| **Days of Treatment by Arm (Active)** | -0.004 | -2.091 | 177 | 0.038 |

**Table S2:** Fixed effects in adjusted autoregressive model. DMN-sgACC FC was specified as the outcome variable. Modeling included subject-level random intercepts and specification of an autoregressive covariance structure, such that scanning sessions occurring more closely in time were expected to be more similar. Because the number of Asian-identifying patients was different between active and sham groups (Table 1), we included this term as a covariate.

| **Term** | **Beta** | ***t*-statistic** | ***Degrees of freedom*** | ***p*-Value** |
|---|---|---|---|---|
| **Days of Treatment** | 0.001 | 0.700 | 177 | 0.485 |
| **Arm (Active)** | 0.010 | 1.312 | 37 | 0.198 |
| **Asian-Identifying** | 0.004 | 0.417 | 37 | 0.679 |
| **Days of Treatment by Arm (Active)** | -0.004 | -2.089 | 177 | 0.038 |

**Table S3:**
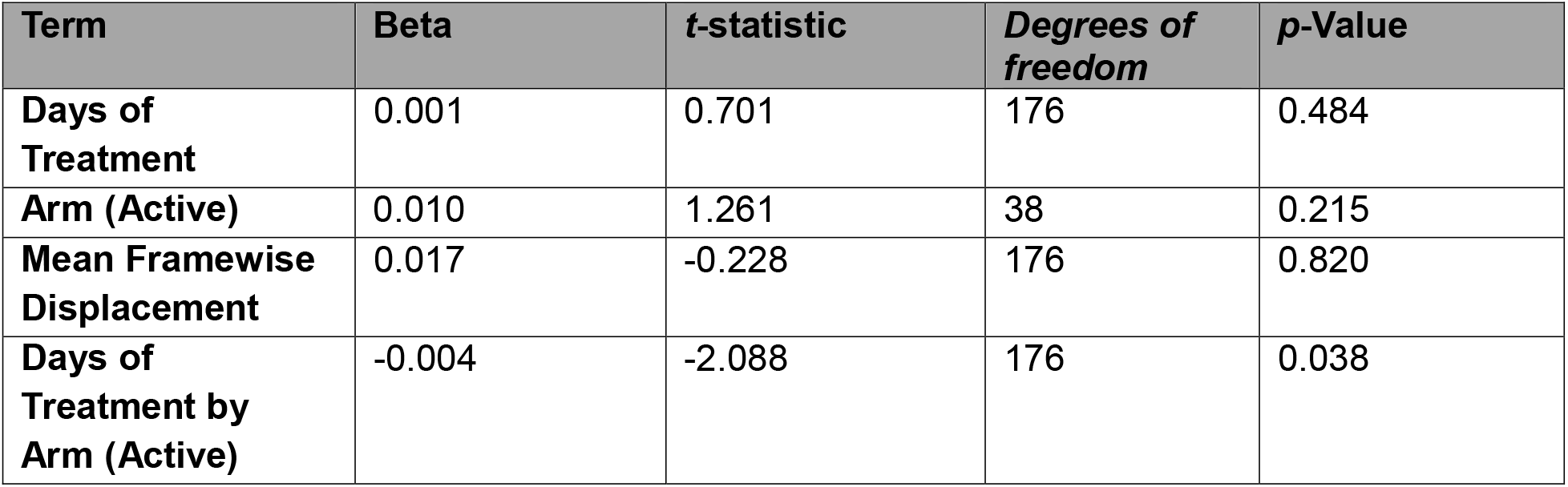
Fixed effects in autoregressive model, covarying for fMRI scan quality. DMN-sgACC FC was specified as the outcome variable. Modeling included subject-level random intercepts and specification of an autoregressive covariance structure, such that scanning sessions occurring more closely in time were expected to be more similar. Because in-scanner head motion often impacts derived fMRI metrics, we included a common estimate of head motion (mean framewise displacement) as a covariate.

**Table S4:** Fixed effects in autoregressive model, covarying for sex assigned at birth. DMN-sgACC FC was specified as the outcome variable. Modeling included subject-level random intercepts and specification of an autoregressive covariance structure, such that scanning sessions occurring more closely in time were expected to be more similar. Because assigned sex exhibited a relationship with DMN-sgACC FC, we included sex assigned at birth as a covariate.

| **Term** | **Beta** | ***t*-statistic** | ***Degrees of freedom*** | ***p*-Value** |
|---|---|---|---|---|
| **Days of Treatment** | 0.001 | 0.741 | 177 | 0.459 |
| **Arm (Active)** | 0.008 | 1.022 | 37 | 0.314 |
| **Sex Assigned at Birth (Male)** | -0.018 | -2.932 | 37 | 0.006 |
| **Days of Treatment by Arm (Active)** | -0.004 | -2.167 | 177 | 0.032 |

**Table S5:** Fixed effects in autoregressive model, covarying for gender identity. DMN-sgACC FC was specified as the outcome variable. Modeling included subject-level random intercepts and specification of an autoregressive covariance structure, such that scanning sessions occurring more closely in time were expected to be more similar. Because gender exhibited a relationship with DMN-sgACC FC, we included self-identified gender as a covariate.

| **Term** | **Beta** | ***t*-statistic** | ***Degrees of freedom*** | ***p*-Value** |
|---|---|---|---|---|
| **Days of Treatment** | 0.001 | 0.743 | 177 | 0.459 |
| **Arm (Active)** | 0.009 | 1.022 | 37 | 0.256 |
| **Male-Identifying** | -0.020 | -3.45 | 37 | 0.001 |
| **Days of Treatment by Arm (Active)** | -0.004 | -2.191 | 177 | 0.030 |

**Table S6:** Fixed effects in autoregressive model including all covariates. DMN-sgACC FC was specified as the outcome variable. Modeling included subject-level random intercepts and specification of an autoregressive covariance structure, such that scanning sessions occurring more closely in time were expected to be more similar.

| **Term** | **Beta** | ***t*-statistic** | ***Degrees of freedom*** | ***p*-Value** |
|---|---|---|---|---|
| **Days of Treatment** | 0.001 | 0.736 | 176 | 0.463 |
| **Arm (Active)** | 0.001 | 1.221 | 35 | 0.230 |
| **Asian-Identifying** | > -0.001 | -0.013 | 35 | 0.990 |
| **Mean Framewise Displacement** | -0.035 | -0.487 | 176 | 0.627 |
| **Sex Assigned at Birth (Male)** | 0.015 | 0.753 | 35 | 0.456 |
| **Male-Identifying** | -0.035 | -1.764 | 35 | 0.086 |
| **Days of Treatment by Arm (Active)** | -0.004 | -2.199 | 176 | 0.029 |

**Table S7:** Fixed effects in simplified, unadjusted model. DMN-sgACC FC was specified as the outcome variable. Modeling included subject-level random intercepts. The only difference between this model and our pre-specified model (**Table S1**) was excluding specification of an autoregressive covariance structure.

| **Term** | **Beta** | ***t*-statistic** | ***Degrees of freedom*** | ***p*-Value** |
|---|---|---|---|---|
| **Days of Treatment** | 0.001 | 0.704 | 177 | 0.482 |
| **Arm (Active)** | 0.010 | 1.254 | 38 | 0.217 |
| **Days of Treatment by Arm (Active)** | -0.004 | -2.091 | 177 | 0.038 |

**Table S8:** Fixed effects in simplified, adjusted model. DMN-sgACC FC was specified as the outcome variable. Modeling included subject-level random intercepts. The only difference between this model and the previous fully-adjusted model (**Table S6**) was excluding specification of an autoregressive covariance structure.

| **Term** | **Beta** | ***t*-statistic** | ***Degrees of freedom*** | ***p*-Value** |
|---|---|---|---|---|
| **Days of Treatment** | 0.001 | 0.736 | 176 | 0.463 |
| **Arm (Active)** | 0.001 | 1.221 | 35 | 0.230 |
| **Asian-Identifying** | > -0.001 | -0.013 | 35 | 0.990 |
| **Mean Framewise Displacement** | -0.035 | -0.487 | 176 | 0.627 |
| **Sex Assigned at Birth (Male)** | 0.015 | 0.753 | 35 | 0.456 |
| **Male-Identifying** | -0.035 | -1.764 | 35 | 0.086 |
| **Days of Treatment by Arm (Active)** | -0.004 | -2.199 | 176 | 0.029 |

**Table S9:** Fixed effects in symptom associations with DMN-sgACC FC. Symptom measures (total score) were specified as the outcome variable. Modeling included subject-level random intercepts. Note IMS is reverse-scored relative to MADRS scores.

| **Term** | **Beta** | ***t*-statistic** | ***Degrees of freedom*** | ***p*-Value** |
|---|---|---|---|---|
| **IMS** |  |  |  |  |
| **Arm (Active)** | 6.134 | 1.698 | 38 | 0.098 |
| **DMN-sgACC FC** | 41.868 | 1.083 | 177 | 0.284 |
| **DMN-sgACC FC by Arm (Active)** | -170.167 | -2.999 | 177 | 0.003 |
| **MADRS-SR** |  |  |  |  |
| **Arm (Active)** | -3.574 | -2.680 | 38 | 0.011 |
| **DMN-sgACC FC** | -7.093 | -0.557 | 177 | 0.578 |
| **DMN-sgACC FC by Arm (Active)** | 56.167 | 3.001 | 177 | 0.003 |
| **MADRS-CR** |  |  |  |  |
| **Arm (Active)** | -8.097 | -2.925 | 34 | 0.006 |
| **DMN-sgACC FC** | -25.979 | 1.083 | 159 | 0.284 |
| **DMN-sgACC FC by Arm (Active)** | 123.567 | 3.033 | 159 | 0.003 |

**Table S10:** Fixed effects in unadjusted exploratory model with triple interaction between days of treatment, study arm, and burst-breathing. DMN-sgACC FC was specified as the outcome variable. Mixed effects models included the listed fixed covariates, as well as random intercepts for each patient to account for non-independence of repeated measurements.

| **Term** | **Beta** | ***t*-statistic** | ***Degrees of freedom*** | ***p*-Value** |
|---|---|---|---|---|
| **Days of Treatment** | 0.001 | 0.677 | 167 | 0.500 |
| **Arm (Active)** | 0.016 | 1.770 | 38 | 0.084 |
| **Burst Breathing** | 0.023 | 0.935 | 167 | 0.351 |
| **Days of Treatment by<br>Arm (Active)** | -0.005 | -2.184 | 167 | 0.030 |
| **Days of Treatment by Burst Breathing** | -0.004 | -0.756 | 167 | 0.451 |
| **Arm (Active) by Burst Breathing** | -0.057 | -1.842 | 167 | 0.067 |
| **Days of Treatment by Burst Breathing by Arm (Active)** | 0.020 | 2.404 | 167 | 0.017 |

**Table S11:**
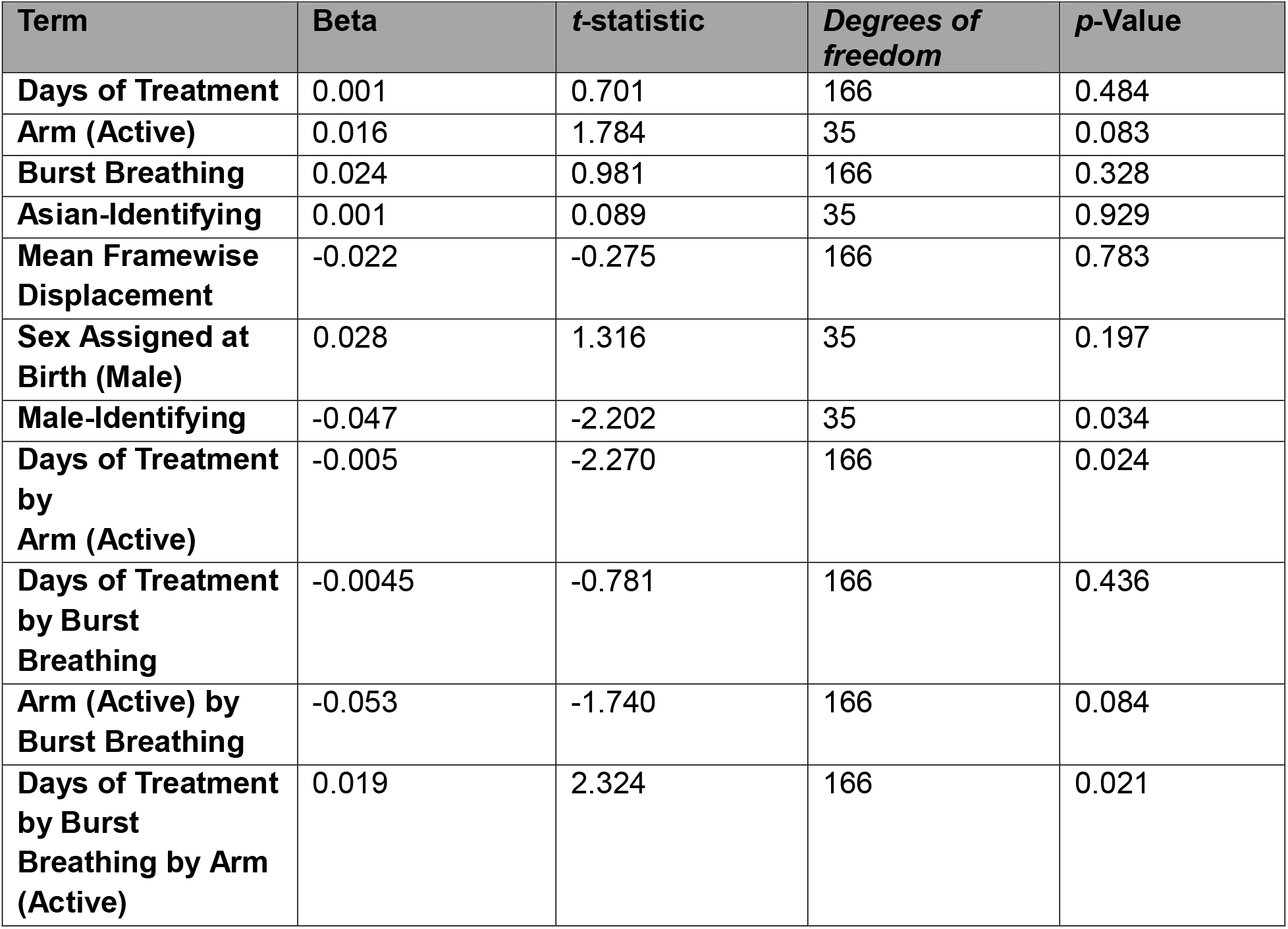
Fixed effects in exploratory model with triple interaction between days of treatment, study arm, and burst-breathing including all covariates. DMN-sgACC FC was specified as the outcome variable. Mixed effects models included the listed fixed covariates, as well as random intercepts for each patient to account for non-independence of repeated measurements.

## References

1. Cao, Z. et al. Global economic burden of depression in 154 countries from 2025 to 2050. Nat Med 1–11 (2026) doi:10.1038/s41591-026-04548-7.

2. Friedrich, M. J. Depression Is the Leading Cause of Disability Around the World. JAMA 317, 1517 (2017).

3. Zhang, Y. et al. Change in the global burden of depression from 1990-2019 and its prediction for 2030. Journal of Psychiatric Research 178, 16–22 (2024).

4. Turner, E. H., Matthews, A. M., Linardatos, E., Tell, R. A. & Rosenthal, R. Selective Publication of Antidepressant Trials and Its Influence on Apparent Efficacy. New England Journal of Medicine 358, 252–260 (2008).

5. Kirsch, I. et al. Initial Severity and Antidepressant Benefits: A Meta-Analysis of Data Submitted to the Food and Drug Administration. PLOS Medicine 5, e45 (2008).

6. Heerlein, K. et al. Real-world evidence from a European cohort study of patients with treatment resistant depression: Treatment patterns and clinical outcomes. Journal of Affective Disorders 290, 334–344 (2021).

7. Dunner, D. L. et al. Prospective, long-term, multicenter study of the naturalistic outcomes of patients with treatment-resistant depression. J Clin Psychiatry 67, 688–695 (2006).

8. Bergfeld, I. O. et al. Treatment-resistant depression and suicidality. J Affect Disord 235, 362–367 (2018).

9. Nelsen, M. R. & Dunner, D. L. Clinical and differential diagnostic aspects of treatment-resistant depression. J Psychiatr Res 29, 43–50 (1995).

10. Cole, E. J. et al. Stanford Accelerated Intelligent Neuromodulation Therapy for Treatment-Resistant Depression. Am J Psychiatry 177, 716–726 (2020).

11. Williams, N. R. et al. High-dose spaced theta-burst TMS as a rapid-acting antidepressant in highly refractory depression. Brain 141, e18 (2018).

12. Mayberg, H. S. et al. Reciprocal limbic-cortical function and negative mood: converging PET findings in depression and normal sadness. Am J Psychiatry 156, 675–682 (1999).

13. Morris, L. S. et al. Ketamine normalizes subgenual cingulate cortex hyper-activity in depression. Neuropsychopharmacol. 45, 975–981 (2020).

14. Demchenko, I. et al. Subgenual anterior cingulate cortex in major depression: a systematic review and meta-analysis of MRI studies with patients and healthy controls. Transl Psychiatry 16, 225 (2026).

15. Liston, C. et al. Default Mode Network Mechanisms of Transcranial Magnetic Stimulation in Depression. Biol Psychiatry 76, 517–526 (2014).

16. Chen, X. et al. Subgenual anterior cingulate cortex functional connectivity abnormalities in depression: insights from brain imaging big data and precision-guided personalized intervention via transcranial magnetic stimulation. Science Bulletin 70, 2676–2690 (2025).

17. Sheline, Y. I., Price, J. L., Yan, Z. & Mintun, M. A. Resting-state functional MRI in depression unmasks increased connectivity between networks via the dorsal nexus. Proceedings of the National Academy of Sciences 107, 11020–11025 (2010).

18. Larson, J., Wong, D. & Lynch, G. Patterned stimulation at the theta frequency is optimal for the induction of hippocampal long-term potentiation. Brain Res 368, 347–350 (1986).

19. Huang, Y.-Z., Edwards, M. J., Rounis, E., Bhatia, K. P. & Rothwell, J. C. Theta burst stimulation of the human motor cortex. Neuron 45, 201–206 (2005).

20. Larson, J. & Munkácsy, E. Theta-burst LTP. Brain Research 1621, 38–50 (2015).

21. Kratter, I. H. et al. Stanford neuromodulation therapy for treatment-resistant depression: a randomized controlled trial confirming efficacy, and an EEG study providing insight into mechanism of action and a potentially predictive biomarker of efficacy. World Psychiatry 25, 105–116 (2026).

22. Cole, E. J. et al. Stanford Neuromodulation Therapy (SNT): A Double-Blind Randomized Controlled Trial. Am J Psychiatry 179, 132–141 (2022).

23. Arai, A., Silberg, J. & Lynch, G. Differences in the refractory properties of two distinct inhibitory circuitries in field CA1 of the hippocampus. Brain Research 704, 298–306 (1995).

24. Bhattacharya, A. et al. Induction of plasticity and metaplasticity using noninvasive brain stimulation. Trends Neurosci 48, 792–807 (2025).

25. Salimi, M. & Ramanathan, D. S. This is IT: How accelerated intermittent theta burst stimulation relieves depression symptoms. Cell 189, 2783–2784 (2026).

26. Gongwer, M. W. et al. A cell type-specific mechanism driving the rapid antidepressant effects of transcranial magnetic stimulation. Cell 189, 3052–3070.e13 (2026).

27. Johnson, S. B. et al. Fronto-insular circuit mechanisms of accelerated intermittent theta burst stimulation. Cell 189, 3071–3090.e27 (2026).

28. Buckner, R. L. & Krienen, F. M. The evolution of distributed association networks in the human brain. Trends in Cognitive Sciences 17, 648–665 (2013).

29. Momi, D. et al. Neurophysiological signatures of Stanford Neuromodulation Therapy in treatment resistant depression. Mol Psychiatry 1–13 (2026) doi:10.1038/s41380-026-03837-4.

30. Gajawelli, N. et al. Increased anti-correlation between the left dorsolateral prefrontal cortex and the default mode network following Stanford Neuromodulation Therapy (SNT): analysis of a double-blinded, randomized, sham-controlled trial. npj Mental Health Res 3, 35 (2024).

31. Fox, M. D., Buckner, R. L., White, M. P., Greicius, M. D. & Pascual-Leone, A. Efficacy of transcranial magnetic stimulation targets for depression is related to intrinsic functional connectivity with the subgenual cingulate. Biol Psychiatry 72, 595–603 (2012).

32. Mayberg, H. S. et al. Deep Brain Stimulation for Treatment-Resistant Depression. Neuron 45, 651–660 (2005).

33. Solomon, E. A., Hassan, U., Trapp, N. T., Boes, A. D. & Keller, C. J. DLPFC TMS suppresses high-frequency neural activity in the human sgACC. Brain Stimul 19, 102985 (2026).

34. Gregory, E. et al. Proximity to an SGC–DLPFC individualized functional target and electric-field modeling do not predict clinical outcomes of rTMS for treatment-resistant depression. Brain Stimulation 19, 103173 (2026).

35. Khosravani, S. et al. Predictive value of subgenual cingulate normative connectivity to TMS treatment site for antidepressant response in routine clinical practice: a prospective, multisite cohort study. Mol Psychiatry 31, 689–700 (2026).

36. Elbau, I. G. et al. Functional Connectivity Mapping for rTMS Target Selection in Depression. Am J Psychiatry 180, 230–240 (2023).

37. Leipold, S. & Moffat, R. Individual-specific precision neuroimaging of learning-related plasticity. Neuroscience & Biobehavioral Reviews 188, 106824 (2026).

38. Gratton, C. & Braga, R. M. Dense Phenotyping of Human Brain Network Organization Using Precision fMRI. Annual Review of Psychology 77, 619–647 (2026).

39. Gratton, C., Nelson, S. M. & Gordon, E. M. Brain-behavior correlations: Two paths toward reliability. Neuron 110, 1446–1449 (2022).

40. Siddiqi, S. H. et al. Precision functional MRI mapping reveals distinct connectivity patterns for depression associated with traumatic brain injury. Science Translational Medicine 15, eabn0441 (2023).

41. Siegel, J. S. et al. Psilocybin desynchronizes the human brain. Nature 632, 131–138 (2024).

42. Siegel, J. S. et al. Precision imaging drug trials to assess target engagement of CNS therapeutics. Science Translational Medicine 18, eaee9231 (2026).

43. Lynch, C. J. et al. Rapid Precision Functional Mapping of Individuals Using Multi-Echo fMRI. Cell Reports 33, 108540 (2020).

44. Cash, R. F. H. et al. Personalized connectivity-guided DLPFC-TMS for depression: Advancing computational feasibility, precision and reproducibility. Hum Brain Mapp 42, 4155–4172 (2021).

45. Ojemann, J. G. et al. Anatomic localization and quantitative analysis of gradient refocused echo-planar fMRI susceptibility artifacts. Neuroimage 6, 156–167 (1997).

46. Hacker, C. D. et al. Resting state network estimation in individual subjects. NeuroImage 82, 616–633 (2013).

47. Gordon, E. M. et al. Precision Functional Mapping of Individual Human Brains. Neuron 95, 791–807.e7 (2017).

48. Braga, R. M. & Buckner, R. L. Parallel Interdigitated Distributed Networks within the Individual Estimated by Intrinsic Functional Connectivity. Neuron 95, 457–471.e5 (2017).

49. Spiegel, D. Utilizing Changes in Human Brain Connectivity to Establish a Dose-Response Relationship Involved in the Therapeutic Actions of Prefrontal Brain Stimulation on Depression Symptoms. https://clinicaltrials.gov/study/NCT04243798 (2026).

50. Nahum, M. et al. Immediate Mood Scaler: Tracking Symptoms of Depression and Anxiety Using a Novel Mobile Mood Scale. JMIR Mhealth Uhealth 5, e44 (2017).

51. Montgomery, S. A. & Åsberg, M. A New Depression Scale Designed to be Sensitive to Change. The British Journal of Psychiatry 134, 382–389 (1979).

52. Fekadu, A., Donocik, J. G. & Cleare, A. J. Standardisation framework for the Maudsley staging method for treatment resistance in depression. BMC Psychiatry 18, 100 (2018).

53. Williams, J. B. W. & Kobak, K. A. Development and reliability of a structured interview guide for the Montgomery Asberg Depression Rating Scale (SIGMA). Br J Psychiatry 192, 52–58 (2008).

54. Lynch, C. J. et al. Prevalent and sex-biased breathing patterns modify functional connectivity MRI in young adults. Nat Commun 11, 5290 (2020).

55. Iadipaolo, A. S. et al. Behavioral Activation Sensitivity and Default Mode Network-Subgenual Cingulate Cortex Connectivity in Youth. Behav Brain Res 333, 135–141 (2017).

56. Hamilton, J. P., Farmer, M., Fogelman, P. & Gotlib, I. H. Depressive Rumination, the Default-Mode Network, and the Dark Matter of Clinical Neuroscience. Biol Psychiatry 78, 224–230 (2015).

57. Shackman, A. J. et al. The integration of negative affect, pain and cognitive control in the cingulate cortex. Nat Rev Neurosci 12, 154–167 (2011).

58. Amemori, S., Graybiel, A. M. & Amemori, K. Cingulate microstimulation induces negative decision-making via reduced top-down influence on primate fronto-cingulo-striatal network. Nat Commun 15, 4201 (2024).

59. Wallis, C. U., Cockcroft, G. J., Cardinal, R. N., Roberts, A. C. & Clarke, H. F. Hippocampal Interaction With Area 25, but not Area 32, Regulates Marmoset Approach–Avoidance Behavior. Cereb Cortex 29, 4818–4830 (2019).

60. Alexander, L. et al. Over-activation of primate subgenual cingulate cortex enhances the cardiovascular, behavioral and neural responses to threat. Nat Commun 11, 5386 (2020).

61. Barrett, L. F. & Simmons, W. K. Interoceptive predictions in the brain. Nat Rev Neurosci 16, 419–429 (2015).

62. Harrison, N. A. et al. Inflammation causes mood changes through alterations in subgenual cingulate activity and mesolimbic connectivity. Biol Psychiatry 66, 407–414 (2009).

63. Nord, C. L. & Garfinkel, S. N. Interoceptive pathways to understand and treat mental health conditions. Trends in Cognitive Sciences 26, 499–513 (2022).

64. Xu, E. et al. Neural Interoceptive Processing Is Modulated by Deep Brain Stimulation to Subcallosal Cingulate Cortex for Treatment-Resistant Depression. Biol Psychiatry Cogn Neurosci Neuroimaging 10, 495–503 (2025).

65. Katsumi, A., Iwata, S. & Tsukiura, T. Roles of the Default Mode Network in Different Aspects of Self-representation When Remembering Social Autobiographical Memories. J Cogn Neurosci 36, 1021–1036 (2024).

66. Spreng, R. N., Mar, R. A. & Kim, A. S. N. The Common Neural Basis of Autobiographical Memory, Prospection, Navigation, Theory of Mind, and the Default Mode: A Quantitative Meta-analysis. J Cogn Neurosci 21, 489–510 (2009).

67. Raichle, M. E. The Brain’s Default Mode Network. Annual Review of Neuroscience 38, 433–447 (2015).

68. Davey, C. G. & Harrison, B. J. The self on its axis: a framework for understanding depression. Transl Psychiatry 12, 23 (2022).

69. Whitfield-Gabrieli, S. et al. Associations and dissociations between default and self-reference networks in the human brain. NeuroImage 55, 225–232 (2011).

70. Qin, P. & Northoff, G. How is our self related to midline regions and the default-mode network? NeuroImage 57, 1221–1233 (2011).

71. Andrews-Hanna, J. R., Saxe, R. & Yarkoni, T. Contributions of episodic retrieval and mentalizing to autobiographical thought: Evidence from functional neuroimaging, resting-state connectivity, and fMRI meta-analyses. NeuroImage 91, 324–335 (2014).

72. Greicius, M. D. et al. Resting-State Functional Connectivity in Major Depression: Abnormally Increased Contributions from Subgenual Cingulate Cortex and Thalamus. Biological Psychiatry 62, 429–437 (2007).

73. Choi, K. S., Riva-Posse, P., Gross, R. E. & Mayberg, H. S. Mapping the ‘Depression Switch’ During Intraoperative Testing of Subcallosal Cingulate Deep Brain Stimulation. JAMA Neurol 72, 1252–1260 (2015).

74. Owens, M. M. et al. Investigation of Psychiatric and Neuropsychological Correlates of Default Mode Network and Dorsal Attention Network Anticorrelation in Children. Cereb Cortex 30, 6083–6096 (2020).

75. Pines, A. R. et al. Dissociable Multi-scale Patterns of Development in Personalized Brain Networks. *bioRxiv* 2021.07.07.451458 (2021) doi:10.1101/2021.07.07.451458.

76. Baum, G. L. et al. Modular Segregation of Structural Brain Networks Supports the Development of Executive Function in Youth. Curr. Biol. 27, 1561–1572.e8 (2017).

77. Pedersen, R. et al. When functional blurring becomes deleterious: Reduced system segregation is associated with less white matter integrity and cognitive decline in aging. NeuroImage 242, 118449 (2021).

78. Chen, X. et al. Disrupted functional and structural connectivity within default mode network contribute to WMH-related cognitive impairment. NeuroImage: Clinical 24, 102088 (2019).

79. Meeker, K. L. et al. Default mode network dedifferentiation predicts cognitive performance in Alzheimer disease. Alzheimer’s & Dementia 16, e044790 (2020).

80. Xia, C. H. et al. Linked dimensions of psychopathology and connectivity in functional brain networks. Nature Communications 9, 3003 (2018).

81. Mirchi, N., Betzel, R. F., Bernhardt, B. C., Dagher, A. & Mišić, B. Tracking mood fluctuations with functional network patterns. Soc Cogn Affect Neurosci 14, 47–57 (2018).

82. Gbyl, K. et al. Electroconvulsive therapy disrupts functional connectivity between hippocampus and posterior default mode network. Prog Neuropsychopharmacol Biol Psychiatry 132, 110981 (2024).

83. Elbau, I. G. et al. Discrete cortico-hippocampal circuit states underlie mood state transitions in depression. 2026.10.11.26365174 Preprint at 10.64898/2026.10.11.26365174 (2026).

84. Vaughn, D. A. et al. Real-world effectiveness of a single-day regimen for transcranial magnetic stimulation using Optimized, Neuroplasticity-Enhanced techniques in Depression (ONE-D): An open-label case series. Transcranial Magnetic Stimulation 5, 100200 (2025).

85. Stimpson, K. H. et al. Personalized continuation therapy with SAINT for maintaining remission in treatment-resistant depression. Transcranial Magnetic Stimulation 6, 100203 (2026).

86. Cook, I. A. et al. Early changes in prefrontal activity characterize clinical responders to antidepressants. Neuropsychopharmacology 27, 120–131 (2002).

87. Tong, X. et al. Early Brain Functional Connectivity Changes Induced by Antidepressants and Placebo. Preprint at 10.1101/2025.08.22.671857 (2025).

88. Zhang, H. et al. Early treatment-related changes in dorsolateral prefrontal cortex activity and functional connectivity as potential biomarkers for antidepressant response in major depressive disorder. Transl Psychiatry 15, 350 (2025).

89. Elbau, I. G. et al. Functional Connectivity Mapping for rTMS Target Selection in Depression. American Journal of Psychiatry (2023) doi:10.1176/appi.ajp.20220306.

90. Fair, D. A. et al. Correction of respiratory artifacts in MRI head motion estimates. NeuroImage 208, 116400 (2020).

91. Zelano, C. et al. Nasal Respiration Entrains Human Limbic Oscillations and Modulates Cognitive Function. J. Neurosci. 36, 12448–12467 (2016).

92. Del Negro, C. A., Funk, G. D. & Feldman, J. L. Breathing matters. Nat Rev Neurosci 19, 351–367 (2018).

93. Kluger, D. S. et al. Modulatory dynamics of periodic and aperiodic activity in respiration-brain coupling. Nat Commun 14, 4699 (2023).

94. Karalis, N. & Sirota, A. Breathing coordinates cortico-hippocampal dynamics in mice during offline states. Nat Commun 13, 467 (2022).

95. Tort, A. B. L., Brankačk, J. & Draguhn, A. Respiration-Entrained Brain Rhythms Are Global but Often Overlooked. Trends in Neurosciences 41, 186–197 (2018).

96. Jhang, J., Park, S., Liu, S., O’Keefe, D. D. & Han, S. A top-down slow breathing circuit that alleviates negative affect in mice. Nat Neurosci 27, 2455–2465 (2024).

97. Raut, R. V. et al. Global waves synchronize the brain’s functional systems with fluctuating arousal. Sci Adv 7, eabf2709 (2021).

98. Dijkstra, E. S. A. et al. Probing prefrontal-sgACC connectivity using TMS-induced heart–brain coupling. Nat. Mental Health 2, 809–817 (2024).

99. Dijkstra, E. et al. Transcranial Magnetic Stimulation–Induced Heart-Brain Coupling: Implications for Site Selection and Frontal Thresholding—Preliminary Findings. Biological Psychiatry Global Open Science 3, 939–947 (2023).

100. Balban, M. Y. et al. Brief structured respiration practices enhance mood and reduce physiological arousal. CR Med 4, (2023).

101. Hofmann, S. G., Sawyer, A. T., Witt, A. A. & Oh, D. The effect of mindfulness-based therapy on anxiety and depression: A meta-analytic review. Journal of Consulting and Clinical Psychology 78, 169–183 (2010).

102. Minns, S. A. et al. When breath lifts your mood: Dynamic everyday links between breathing, affect, and emotion regulation in remitted depression. Journal of Affective Disorders 396, 120686 (2026).

103. Kunik, M. E. et al. Surprisingly High Prevalence of Anxiety and Depression in Chronic Breathing Disorders. CHEST 127, 1205–1211 (2005).

104. Sharma, A., Barrett, M. S., Cucchiara, A. J., Gooneratne, N. S. & Thase, M. E. A Breathing-based Meditation Intervention for Patients with Major Depressive Disorder Following Inadequate Response to Antidepressants: A Randomized Pilot Study. J Clin Psychiatry 78, e59–e63 (2017).

105. Drysdale, A. T. et al. Resting-state connectivity biomarkers define neurophysiological subtypes of depression. Nat Med 23, 28–38 (2017).

106. Chen, C. et al. Stable depression subtypes identified using functional connectome normative deviation models and their response to rTMS. Mol Psychiatry 1–10 (2026) doi:10.1038/s41380-026-03634-z.

107. Liu, X. et al. Adolescents with major depression featured by sensory-association subtyping show divergent information dynamics and streams. 2025.03.29.646114 Preprint at 10.1101/2025.03.29.646114 (2025).

108. Sun, J. et al. Mapping development trajectories of default mode network dysfunction in major depressive disorder using the subtype and stage inference model. Journal of Affective Disorders 403, 121433 (2026).

109. Dickey, C. W. et al. Transcranial magnetic stimulation to the dorsolateral prefrontal cortex modulates single-neuron activity in humans. Proceedings of the National Academy of Sciences 123, e2610803123 (2026).

110. Lv, Y. et al. Mapping shared and specific cortical after-effects of repetitive TMS on brain function. BMC Med 24, 428 (2026).

111. Herrero, J. L. et al. Inducing neuroplasticity through intracranial θ-burst stimulation in the human sensorimotor cortex. J Neurophysiol 126, 1723–1739 (2021).

112. van Rooij, S. J. H., Arulpragasam, A. R., McDonald, W. M. & Philip, N. S. Accelerated TMS - moving quickly into the future of depression treatment. Neuropsychopharmacol. 49, 128–137 (2024).

113. Kozyrev, V., Staadt, R., Eysel, U. T. & Jancke, D. TMS-induced neuronal plasticity enables targeted remodeling of visual cortical maps. Proceedings of the National Academy of Sciences 115, 6476–6481 (2018).

114. Downar, J., Siddiqi, S. H., Mitra, A., Williams, N. & Liston, C. Mechanisms of Action of TMS in the Treatment of Depression. Curr Top Behav Neurosci 66, 233–277 (2024).

115. Vetencourt, J. F. M. et al. The Antidepressant Fluoxetine Restores Plasticity in the Adult Visual Cortex. Science 320, 385–388 (2008).

116. Grieco, S. F. et al. Subanesthetic Ketamine Reactivates Adult Cortical Plasticity to Restore Vision from Amblyopia. Current Biology 30, 3591–3603.e8 (2020).

117. Charles James, J. & Funke, K. Repetitive transcranial magnetic stimulation reverses reduced excitability of rat visual cortex induced by dark rearing during early critical period. Dev Neurobiol 80, 399–410 (2020).

118. Calder, A. E. & Hasler, G. Towards an understanding of psychedelic-induced neuroplasticity. Neuropsychopharmacol. 48, 104–112 (2023).

119. Nardou, R. et al. Psychedelics reopen the social reward learning critical period. Nature 618, 790–798 (2023).

120. Cicchetti, D. & Rogosch, F. A. Equifinality and multifinality in developmental psychopathology. Development and Psychopathology 8, 597–600 (1996).

121. Solmi, M. et al. Age at onset of mental disorders worldwide: large-scale meta-analysis of 192 epidemiological studies. Mol Psychiatry 27, 281–295 (2022).

122. Sicorello, M. et al. Emotion regulation capacity lacks a shared neural signature. Nature 1–9 (2026) doi:10.1038/s41586-026-11203-1.

123. Sackeim, H. A. The definition and meaning of treatment-resistant depression. J Clin Psychiatry 62 **Suppl 16**, 10–17 (2001).

124. Miller, I. W., Norman, W. H., Bishop, S. B. & Dow, M. G. The Modified Scale for Suicidal Ideation: Reliability and validity. Journal of Consulting and Clinical Psychology 54, 724–725 (1986).

125. Rossi, S. et al. Safety and recommendations for TMS use in healthy subjects and patient populations, with updates on training, ethical and regulatory issues: Expert Guidelines. Clin Neurophysiol 132, 269–306 (2021).

126. Posner, K. et al. The Columbia–Suicide Severity Rating Scale: Initial Validity and Internal Consistency Findings From Three Multisite Studies With Adolescents and Adults. AJP 168, 1266–1277 (2011).

127. Young, R. C., Biggs, J. T., Ziegler, V. E. & Meyer, D. A. A Rating Scale for Mania: Reliability, Validity and Sensitivity. The British Journal of Psychiatry 133, 429–435 (1978).

128. Gorgolewski, K. J. et al. The brain imaging data structure, a format for organizing and describing outputs of neuroimaging experiments. Sci Data 3, 160044 (2016).

129. Esteban, O. et al. fMRIPrep: a robust preprocessing pipeline for functional MRI. Nat Methods 16, 111–116 (2019).

130. Tustison, N. J. et al. N4ITK: improved N3 bias correction. IEEE Trans Med Imaging 29, 1310–1320 (2010).

131. Fischl, B. FreeSurfer. Neuroimage 62, 774–781 (2012).

132. Glasser, M. F. et al. The minimal preprocessing pipelines for the Human Connectome Project. Neuroimage 80, 105–124 (2013).

133. Jenkinson, M., Bannister, P., Brady, M. & Smith, S. Improved optimization for the robust and accurate linear registration and motion correction of brain images. Neuroimage 17, 825–841 (2002).

134. Andersson, J. L. R., Skare, S. & Ashburner, J. How to correct susceptibility distortions in spin-echo echo-planar images: application to diffusion tensor imaging. Neuroimage 20, 870–888 (2003).

135. Greve, D. N. & Fischl, B. Accurate and robust brain image alignment using boundary-based registration. Neuroimage 48, 63–72 (2009).

136. Ciric, R. et al. Mitigating head motion artifact in functional connectivity MRI. Nat Protoc 13, 2801–2826 (2018).

137. Mehta, K. et al. XCP-D: A robust pipeline for the post-processing of fMRI data. Imaging Neuroscience 2, 1–26 (2024).

138. Marcus, D. S. et al. Informatics and data mining tools and strategies for the human connectome project. Front Neuroinform 5, 4 (2011).

139. Rosen, A. F. G. et al. Quantitative assessment of structural image quality. Neuroimage 169, 407–418 (2018).

140. Pines, A. R. et al. Psychedelics disrupt hierarchical cortical propagations in the default mode network of humans and mice. Proceedings of the National Academy of Sciences 123, e2522000123 (2026).

141. Li, H., Satterthwaite, T. & Fan, Y. Large-scale sparse functional networks from resting state fMRI. Neuroimage 156, 1–13 (2017).

142. Cui, Z. et al. Individual Variation in Functional Topography of Association Networks in Youth. Neuron 106, 340–353.e8 (2020).

143. Pines, A. R. et al. Dissociable multi-scale patterns of development in personalized brain networks. Nat Commun 13, 2647 (2022).

144. Keller, A. S. et al. Personalized functional brain network topography is associated with individual differences in youth cognition. Nat Commun 14, 8411 (2023).

145. Lee, D. D. & Seung, H. S. Learning the parts of objects by non-negative matrix factorization. Nature 401, 788–791 (1999).

146. Shanmugan, S. et al. Sex differences in the functional topography of association networks in youth. Proceedings of the National Academy of Sciences 119, e2110416119 (2022).

147. Wise, T. et al. Instability of default mode network connectivity in major depression: a two-sample confirmation study. Transl Psychiatry 7, e1105 (2017).

148. Kaiser, R. H. et al. Dynamic Resting-State Functional Connectivity in Major Depression. Neuropsychopharmacology 41, 1822–1830 (2016).

149. Mulders, P. C., van Eijndhoven, P. F., Schene, A. H., Beckmann, C. F. & Tendolkar, I. Resting-state functional connectivity in major depressive disorder: A review. Neurosci Biobehav Rev 56, 330–344 (2015).

150. Chen, A. C. et al. Causal interactions between fronto-parietal central executive and default-mode networks in humans. Proc Natl Acad Sci U S A 110, 19944–19949 (2013).

151. Baeken, C., Duprat, R., Wu, G.-R., De Raedt, R. & van Heeringen, K. Subgenual Anterior Cingulate-Medial Orbitofrontal Functional Connectivity in Medication-Resistant Major Depression: A Neurobiological Marker for Accelerated Intermittent Theta Burst Stimulation Treatment? Biol Psychiatry Cogn Neurosci Neuroimaging 2, 556–565 (2017).

152. Baeken, C. et al. Accelerated HF-rTMS in treatment-resistant unipolar depression: Insights from subgenual anterior cingulate functional connectivity. World J Biol Psychiatry 15, 286–297 (2014).

153. Philip, N. S., Barredo, J., Aiken, E. & Carpenter, L. L. Neuroimaging Mechanisms of Therapeutic Transcranial Magnetic Stimulation for Major Depressive Disorder. Biol Psychiatry Cogn Neurosci Neuroimaging 3, 211–222 (2018).

154. Berman, M. G. et al. Depression, rumination and the default network. Soc Cogn Affect Neurosci 6, 548–555 (2011).

155. Chai, X. J. et al. Altered Intrinsic Functional Brain Architecture in Children at Familial Risk of Major Depression. Biol Psychiatry 80, 849–858 (2016).

156. Hamilton, J. P. et al. Default-Mode and Task-Positive Network Activity in Major Depressive Disorder: Implications for Adaptive and Maladaptive Rumination. Biological Psychiatry 70, 327–333 (2011).

157. Philippi, C. L., Motzkin, J. C., Pujara, M. S. & Koenigs, M. Subclinical depression severity is associated with distinct patterns of functional connectivity for subregions of anterior cingulate cortex. J Psychiatr Res 71, 103–111 (2015).

158. Zhu, X. et al. Evidence of a dissociation pattern in resting-state default mode network connectivity in first-episode, treatment-naive major depression patients. Biol Psychiatry 71, 611–617 (2012).

159. Van Essen, D. C. et al. The Brain Analysis Library of Spatial maps and Atlases (BALSA) database. NeuroImage 144, 270–274 (2017).

160. Romer, A. L. & Pizzagalli, D. A. Is executive dysfunction a risk marker or consequence of psychopathology? A test of executive function as a prospective predictor and outcome of general psychopathology in the adolescent brain cognitive development study®. Developmental Cognitive Neuroscience 51, 100994 (2021).

